# Trends, determinants, and socioeconomic inequality in cardiometabolic triple burden among ever-married non-pregnant women aged 18-49 years in Bangladesh: a repeated cross-sectional analysis of BDHS 2017-18 and 2022

**DOI:** 10.64898/2026.11.28.26369174

**Authors:** Junayed Ahmed, Rakhi Nandi

## Abstract

The co-occurrence of obesity, hypertension, and diabetes represents an important form of cardiometabolic multimorbidity, yet evidence on this triple burden among reproductive-aged women in Bangladesh remains limited. We analysed two nationally representative Bangladesh Demographic and Health Survey (BDHS) waves (2017–18 and 2022; pooled n = 9,164) among ever-married, non-pregnant women aged 18–49 years with valid biomarker data. As triple burden was rare (54 events in 2017–18; 80 in 2022), the primary model was a survey-weighted pooled logistic regression, with multiple burden (double or triple) as a sensitivity outcome. Concentration indices (Wagstaff, Erreygers) quantified inequality, and a composition–residual decomposition assessed temporal change. Triple burden prevalence increased from 1.12% (95% confidence interval [CI]: 0.75, 1.48) in 2017–18 to 1.73% (95% CI: 1.29, 2.17) in 2022, a 54.5% relative increase, but the adjusted survey-year effect was not statistically significant (odds ratio [OR] = 1.36, 95% CI: 0.89 to 2.09). Odds were higher among women aged 35–49 than 18–24 years (OR = 42.02, 95% CI: 8.64 to 204.28) and in the richest than the poorest quintile (OR = 9.37, 95% CI: 2.51 to 34.92), and lower with current breastfeeding (OR = 0.22, 95% CI: 0.06 to 0.78). Decomposition attributed 32.6% of the model-predicted change to composition (95% CI excluded zero) and 67.4% to year/residual effects (95% CI included zero). The Wagstaff concentration index indicated strong pro-rich concentration (0.519 in 2017–18; 0.344 in 2022), whereas the Erreygers index was unchanged (0.023 in both waves). Triple burden was higher in 2022 by point estimate and is strongly concentrated among wealthier women. Integrated screening for all three conditions within family planning and postnatal care services, with antenatal care as a further contact point, warrants consideration, particularly for women aged 35–49 years.

## 1. Introduction

Non-communicable diseases (NCDs) now account for approximately 70% of all deaths in Bangladesh [1] and their burden continues to grow. The Global Burden of Disease Study 2021 estimated that diabetes alone affected 529 million people globally, with the largest relative increases anticipated in middle-income countries [2]. The International Diabetes Federation documented 537 million adults living with diabetes in 2021, nearly half undiagnosed [3]. Bangladesh’s urban population grew from 21.3 million in 1990 to over 53 million by 2014, with projections of 112.4 million by 2050 [4,5]. Bangladesh is also undergoing a nutrition transition and faces a double burden of malnutrition, with undernutrition persisting alongside rapidly rising overweight, obesity, and related NCDs [6].

Women of reproductive age (18 to 49 years) are a critically important and analytically underserved population in cardiometabolic research. Their metabolic health carries dual public health significance: it affects their own long-term risk of cardiovascular disease, kidney disease, and disability, and it simultaneously shapes pregnancy outcomes and offspring health. Maternal obesity is associated with gestational hypertension, preeclampsia, gestational diabetes mellitus, preterm birth, and adverse fetal outcomes [7,8]. In-utero exposure to maternal metabolic dysfunction may programme increased cardiometabolic risk in offspring, potentially contributing to an intergenerational cycle within the Developmental Origins of Health and Disease framework [9,10].

Obesity, hypertension, and diabetes are biologically interlinked through shared pathophysiological pathways. Visceral adiposity promotes insulin resistance through free fatty acid release, adipokine dysregulation, and pro-inflammatory cascades [11,12]. Insulin resistance drives reduced glucose disposal leading to type 2 diabetes, while simultaneously activating the sympathetic nervous system and the renin-angiotensin-aldosterone system, elevating blood pressure [13,14]. All three conditions can therefore coexist in the same woman. When all three are simultaneously present, this study terms the condition cardiometabolic triple burden, which represents a distinct form of cardiometabolic multimorbidity.

Most Bangladesh-based studies have examined obesity, hypertension, and diabetes separately or as two-condition comorbidities [15,16]. Kibria et al. (2021) examined clustering of these three conditions by socioeconomic status but did not construct a four-category burden variable, apply concentration index methodology to the combined burden, or perform temporal decomposition [17]. To our knowledge, no nationally representative study has characterized cardiometabolic triple burden as a distinct outcome, quantified its socioeconomic inequality, or decomposed its temporal change among reproductive-aged women in Bangladesh. Previous studies across South Asian and low- and middle-income country (LMIC) settings have identified female sex, higher wealth, and urban residence as consistent determinants of NCD multimorbidity [18–21]. The present study uses the two most recent Bangladesh Demographic and Health Survey (BDHS) waves to: (1) estimate prevalence and temporal trends of cardiometabolic triple burden using a four-category intraindividual burden variable; (2) identify sociodemographic determinants; (3) quantify socioeconomic inequality; and (4) decompose the temporal change into compositional and residual components.

## 2. Methods

### 2.1 Study design and data source

A repeated cross-sectional design was applied using BDHS 2017–18 and BDHS 2022, two nationally representative surveys employing a two-stage stratified cluster sampling design [22]. The surveys were carried out by the National Institute of Population Research and Training (NIPORT) under the Ministry of Health and Family Welfare, Government of Bangladesh, with technical support from The Demographic and Health Surveys (DHS) Program funded by the United States Agency for International Development (USAID). The DHS Program incorporates standardized biomarker data collection including anthropometry, blood pressure, and fasting plasma glucose, with field-validated measurements across country contexts [22]. For pooled analyses, year-specific primary sampling unit (PSU) and strata identifiers were created to prevent cross-wave overlap. All analyses accounted for the complex survey design using sampling weights, clustering, and stratification.

### 2.2 Study population, eligibility, and sample flow

The analytical sample comprised ever-married women aged 18 to 49 years who were not currently pregnant at the time of survey and had valid measurements of body mass index (BMI), blood pressure, and blood glucose. Pregnant women were excluded because pregnancy physiologically alters these biomarkers, making cardiometabolic burden classification unreliable. Table 1 presents the participant flow. From the merged Individual Recode and Person Recode files, 20,127 ever-married women were identified in BDHS 2017–18 and 30,078 in BDHS 2022. After restricting to age 18 to 49 years, excluding currently pregnant women, and applying biomarker validity checks, the final analytical samples were 4,557 women in BDHS 2017–18 and 4,607 in BDHS 2022 (pooled n = 9,164).

**Table 1.** Participant flow and final analytical sample, BDHS 2017–18 and BDHS 2022.

| **Step** | **BDHS 2017–18** | **BDHS 2022** |
|---|---|---|
| Merged IR-PR sample (ever-married women) | 20,127 | 30,078 |
| Aged 18–49 years | 19,476 | 29,213 |
| Non-pregnant | 18,463 | 27,644 |
| Valid BMI (obesity indicator) | 18,158 | 9,116 |
| Valid BMI and blood pressure (obesity and hypertension) | 4,809 | 4,690 |
| **Final analytical sample (valid BMI, BP, and glucose biomarkers)** | **4,557** | **4,607** |

*IR = Individual Recode; PR = Person Recode; BP = blood pressure; BMI = body mass index. The large drop in sample size at the BMI step in BDHS 2022 and at the BP step in BDHS 2017–18 reflects differences between survey waves in which a subsample of eligible women received each biomarker measurement, rather than a data-cleaning artefact. The pooled complete-case regression sample was 9,164 with no additional exclusions for missing covariates.*

No a priori sample size calculation was performed for this secondary analysis; the achieved sample reflects the full eligible population meeting inclusion criteria in each BDHS wave. The achieved events-per-variable ratio for the primary triple burden model (134 events across 24 estimated parameters) is reported in Section 2.6, and alternative case-definition sensitivity analyses (Section 3.7) were used to assess the robustness of estimates given this constraint.

### 2.3 Outcome variable: cardiometabolic burden

Four cardiometabolic burden categories were constructed based on the intraindividual count of co-occurring conditions: no burden (none of the three conditions), single burden (any one condition), double burden (any two conditions), and triple burden (all three conditions simultaneously). Two derived binary outcomes were created: triple burden (yes vs. no), used as the primary adjusted outcome; and multiple burden (double or triple vs. no/single burden), used as a sensitivity outcome. Because triple burden was rare with 54 events in BDHS 2017–18 and 80 in BDHS 2022, with several subgroup cells containing zero events, a four-category multinomial logistic regression produced unstable triple-burden estimates. Accordingly, the four-category burden variable was retained for descriptive and bivariate analysis only; the final adjusted model used pooled binary logistic regression for triple burden vs. all others.

### 2.4 Case definitions

Obesity was operationalized as BMI of 27.5 kg/m² or above, using the Asian-specific high-risk public health action threshold identified by the World Health Organization (WHO) Expert Consultation (2004) [23]; this is not the universal WHO obesity cutoff of 30 kg/m². The choice is supported by evidence that South Asians face equivalent type 2 diabetes risk at substantially lower BMIs than European populations [24]. Hypertension was defined as systolic blood pressure (SBP) of 140 mmHg or above, or diastolic blood pressure (DBP) of 90 mmHg or above, or use of prescribed antihypertensive medication, per WHO (2013) criteria [25], equivalent to the Seventh Joint National Committee (JNC-7) threshold [26]. Diabetes was defined as fasting plasma glucose (FPG) of 7.0 mmol/L or above, or use of prescribed glucose-lowering medication, per WHO (2006) criteria [27]. Biomarker variables differed in name and scale across BDHS waves and were harmonized following DHS technical documentation guidance. Sensitivity analyses applied alternative obesity thresholds (BMI of 25.0 and 30.0 kg/m²) and the American Heart Association/American College of Cardiology (AHA/ACC) 2017 hypertension criterion (SBP of 130 mmHg or above, or DBP of 80 mmHg or above) [28].

### 2.5 Independent variables

Sociodemographic covariates included age groups (18 to 24, 25 to 34, 35 to 49 years), educational attainment (no education, primary, secondary, higher), wealth index quintile (poorest to richest), place of residence (urban/rural), administrative division, parity group (0, 1 to 2, 3 or more children), media exposure (any vs. none), marital status, current breastfeeding status, and working status. The DHS wealth index quintile served as the socioeconomic ranking variable for concentration index analysis. Detailed occupation was not used as a covariate due to sparse cells; working status was used instead. Administrative division was recoded to a single harmonized eight-category scheme prior to pooling, reconciling the 2022 official spelling change for two divisions (Barisal→Barishal; Chittagong→Chattogram) so that each division category drew on data from both survey waves.

### 2.6 Statistical analysis

All analyses incorporated complex survey design via sampling weights, PSUs, and stratification. Weighted prevalence estimates with 95% CIs were calculated for each burden category per wave, and associations between background characteristics and burden categories were tested with survey-adjusted chi-square tests (S1 Table). Survey-weighted pooled logistic regression was the primary adjusted approach, with triple burden vs. all others as the outcome. A sensitivity model used multiple burden vs. no/single burden. Both models adjusted for all covariates were listed in Section 2.5 and included a survey-year dummy variable. Adjusted predicted probabilities by sociodemographic subgroup were estimated using marginal standardization. The achieved events-per-variable ratio for the primary triple burden model was approximately 5.6 (134 events; 24 estimated parameters, including seven administrative division indicators). As an additional sensitivity check for BMI ≥30 triple burden, models using collapsed age categories (18–34 and 35–49 years) were fitted because no events occurred in the original 18–24-year reference group under either hypertension threshold; the survey-design specification and other covariates were retained.

Socioeconomic inequality was quantified using the Wagstaff normalized concentration index, adjusted for the bounded binary outcome [29], and the Erreygers corrected concentration index as an alternative absolute measure [30]. The standard (unadjusted) concentration index was also computed for reference and is reported alongside the two adjusted indices in Table 7, with all indices ranked by the DHS wealth index. Concentration curves, which plot the cumulative share of the outcome against the cumulative share of women ranked from poorest to richest, were drawn for triple burden (Fig 5) and for multiple burden (S2 Fig); a curve lying below the line of equality indicates pro-rich concentration. The index values by survey year are shown in S3 Fig. Temporal change in triple burden was decomposed using a nonlinear pooled standardization decomposition approach, partitioning the change into a composition effect (shifts in population characteristics between waves) and a year/residual effect (changes in associations and unmeasured factors). Both BDHS 2017–18 and BDHS 2022 were used as reference groups and results averaged to address reference-group sensitivity, following guidance on Fairlie-type decompositions [31,32]. Uncertainty in the nonlinear decomposition estimates was approximated using the delta method, based on gradients of the counterfactual predicted probabilities and the survey-adjusted variance–covariance matrix of the fitted logistic regression model. For the concentration indices, standard errors were estimated using 500 bootstrap replications with primary sampling units resampled within strata. Approximate 95% confidence intervals were constructed as the point estimate ± 1.96 times the bootstrap standard error. The study was reported following the Strengthening the Reporting of Observational Studies in Epidemiology (STROBE) statement [33] (S1 Checklist). All analyses were performed in R version 4.5.2 using RStudio. Statistical significance was set at a level of 0.05.

### 2.7 Ethical considerations

This study used publicly available, de-identified secondary data. BDHS protocols received ethical clearance from the ICF Institutional Review Board and the Bangladesh Medical Research Council. All survey respondents provided informed consent prior to participation. Secondary analysis of de-identified DHS data does not require additional ethical approval. Data access was obtained through the DHS Program online portal (https://dhsprogram.com).

### 2.8 Use of generative AI tools

During the preparation of this manuscript, the authors used Claude Sonnet 5.5 (Anthropic) to assist with data analysis coding and to improve the readability and language clarity of the text. All AI-assisted outputs and text were carefully reviewed, edited, and verified by the authors, who take full responsibility for the accuracy and integrity of the published work.

## 3. Results

### 3.1 Weighted prevalence of individual cardiometabolic conditions

Table 2 and Fig 1 present weighted prevalence with 95% CIs for the three conditions. Obesity increased from 15.34% (95% CI: 14.17, 16.51) in 2017–18 to 18.91% (95% CI: 17.59, 20.24) in 2022, an absolute increase of 3.57 percentage points. Diabetes showed the steepest increase, rising from 8.61% (95% CI: 7.59, 9.62) to 14.32% (95% CI: 13.04, 15.60), a 66.3% relative increase. Hypertension declined from 22.12% (95% CI: 20.73, 23.51) to 16.42% (95% CI: 15.24, 17.60). Possible explanations for the diabetes and hypertension trends are discussed in Section 4.3.

**Fig 1.**
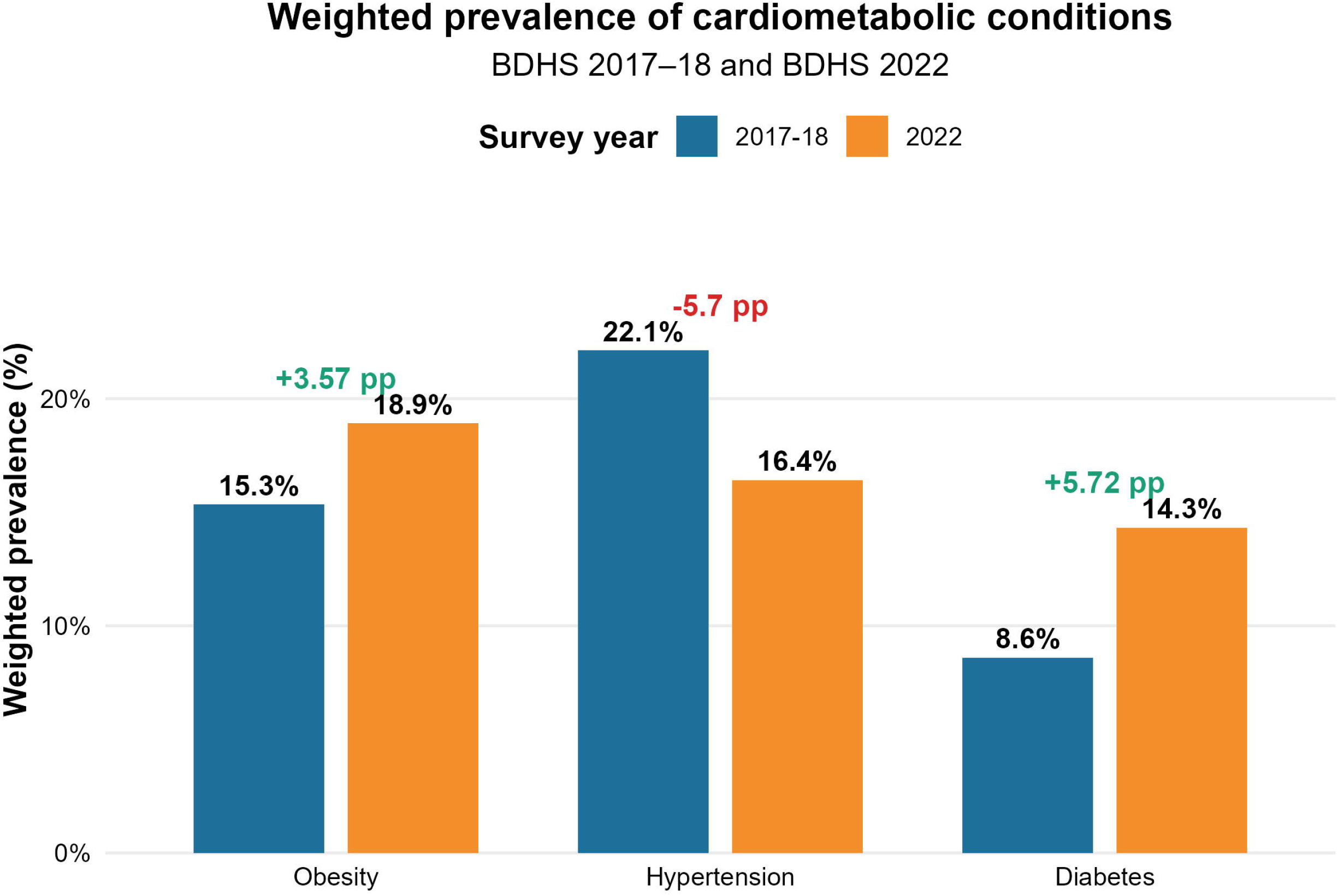
Weighted prevalence of individual cardiometabolic conditions among reproductive-aged women in Bangladesh, BDHS 2017–18 and BDHS 2022.

**Table 2.** Weighted prevalence (%) with 95% confidence intervals of individual cardiometabolic conditions among reproductive-aged women, BDHS 2017–18 and BDHS 2022.

| **Condition** | **2017–18% (95% CI)** | **2022% (95% CI)** | **Absolute change (pp)** | **Relative change (%)** |
|---|---|---|---|---|
| Obesity (BMI ≥27.5 kg/m<sup>2</sup>) | 15.34 (14.17, 16.51) | 18.91 (17.59, 20.24) | +3.57 | +23.3 |
| Hypertension | 22.12 (20.73, 23.51) | 16.42 (15.24, 17.60) | −5.70 | −25.8 |
| Diabetes (FPG ≥7.0 mmol/L or medication) | 8.61 (7.59, 9.62) | 14.32 (13.04, 15.60) | +5.71 | +66.3 |

*pp = percentage points; FPG = fasting plasma glucose; BMI = body mass index; BDHS = Bangladesh Demographic and Health Survey. The large increase in diabetes prevalence should be interpreted cautiously given potential differences in testing coverage and fasting protocols between survey waves. The decline in hypertension is discussed in Section 4.3.*

### 3.2 Cardiometabolic burden categories

Table 3 and Fig 2 show the distribution of burden categories. The proportion with no burden declined from 64.36% (95% CI: 62.73, 65.98) to 62.38% (95% CI: 60.74, 64.03). Single burden was broadly stable (26.34% in 2017–18 and 27.31% in 2022). Double burden increased from 8.19% (95% CI: 7.26, 9.12) to 8.58% (95% CI: 7.65, 9.52). Triple burden increased from 1.12% (95% CI: 0.75, 1.48) to 1.73% (95% CI: 1.29, 2.17), a 54.5% relative increase. Combined multiple burden rose from 9.31% (95% CI: 8.30, 10.31) to 10.31% (95% CI: 9.30, 11.32). Distributions by background characteristics are given in S1 Table.

**Fig 2.**
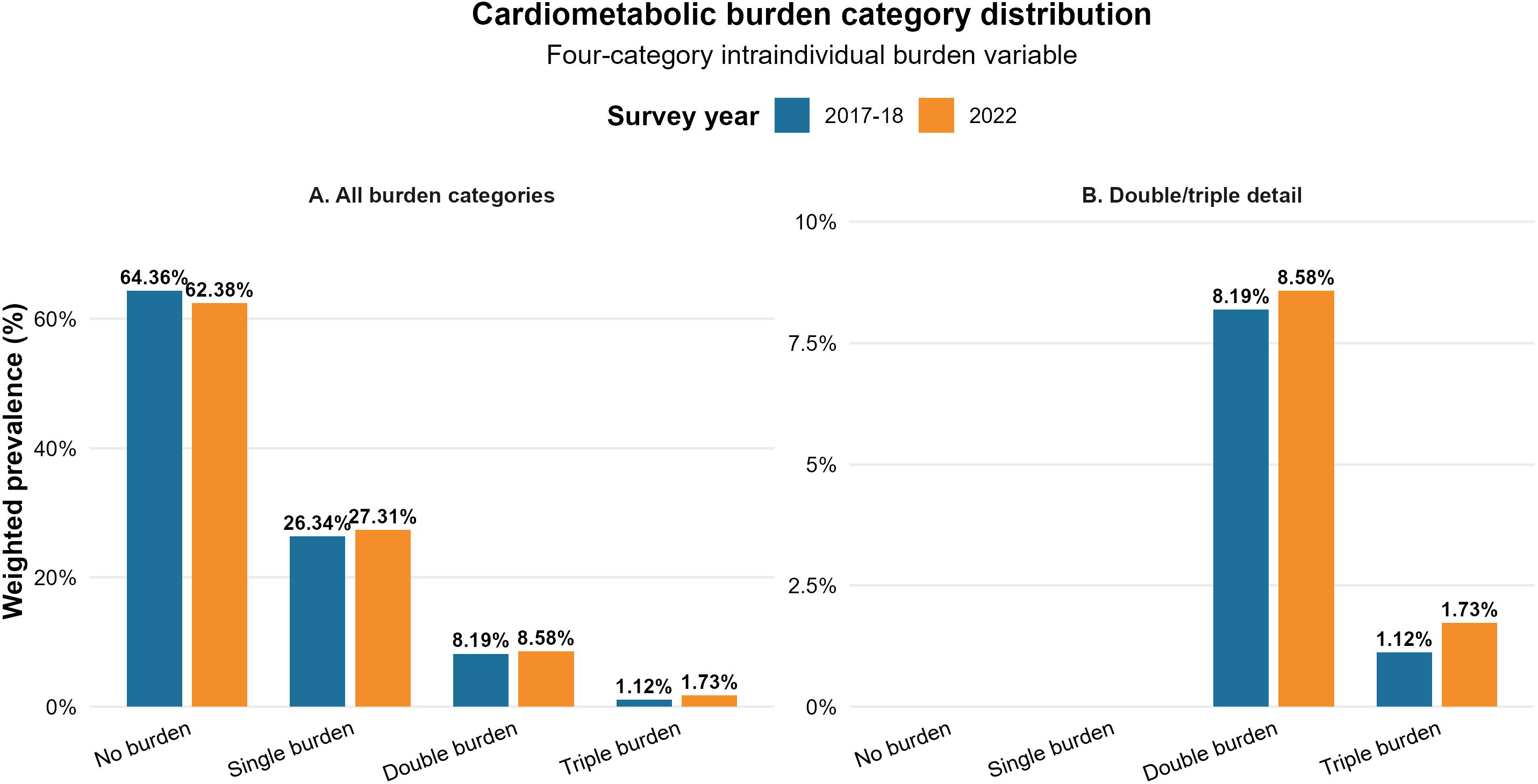
Cardiometabolic burden category distribution among reproductive-aged women in Bangladesh, BDHS 2017–18 and BDHS 2022.

**Table 3.** Weighted prevalence (%) with 95% confidence intervals of cardiometabolic burden categories among reproductive-aged women, BDHS 2017–18 and BDHS 2022.

| **Burden category** | **2017–18% (95% CI)** | **2022% (95% CI)** | **Absolute change (pp)** | **Relative change (%)** |
|---|---|---|---|---|
| No burden (0 conditions) | 64.36 (62.73, 65.98) | 62.38 (60.74, 64.03) | −1.98 | −3.1 |
| Single burden (1 condition) | 26.34 (24.87, 27.81) | 27.31 (25.82, 28.79) | +0.97 | +3.7 |
| Double burden (2 conditions) | 8.19 (7.26, 9.12) | 8.58 (7.65, 9.52) | +0.39 | +4.8 |
| Triple burden (3 conditions) | 1.12 (0.75, 1.48) | 1.73 (1.29, 2.17) | +0.61 | +54.5 |
| **Multiple burden (double + triple)** | **9.31 (8.30, 10.31)** | **10.31 (9.30, 11.32)** | **+1.01** | **+10.8** |

*pp = percentage points. Triple burden = simultaneous co-occurrence of obesity, hypertension, and diabetes (n = 54 events in 2017–18; n = 80 in 2022). Multiple burden = double or triple burden combined.*

### 3.3 Determinants of triple burden: adjusted logistic regression

Table 4 presents odds ratios from the primary model for triple burden and the sensitivity model for multiple burden. Survey year 2022 was not significantly associated with triple burden (OR = 1.36, 95% CI: 0.89 to 2.09, p = 0.159) or multiple burden (OR = 1.02, 95% CI: 0.86 to 1.21, p = 0.842) after adjustment.

**Table 4.** Adjusted odds ratios for triple burden (primary model) and multiple burden (sensitivity model) among reproductive-aged women, pooled BDHS 2017–18 and 2022 (n = 9,164).

| **Variable** | **Triple burden OR (95% CI)** | **p value** | **Multiple burden OR (95% CI)** | **p value** |
|---|---|---|---|---|
| Survey year: 2022 vs. 2017–18 | 1.36 (0.89, 2.09) | 0.159 | 1.02 (0.86, 1.21) | 0.842 |
| Age: 25–34 vs. 18–24 years | 8.79 (1.81, 42.66) | 0.007 | 3.98 (2.64, 6.00) | <0.001 |
| Age: 35–49 vs. 18–24 years | 42.02 (8.64, 204.28) | <0.001 | 7.86 (5.12, 12.06) | <0.001 |
| Residence: rural vs. urban | 1.01 (0.64, 1.61) | 0.953 | 0.86 (0.71, 1.04) | 0.125 |
| Education: primary vs. no education | 1.13 (0.57, 2.24) | 0.733 | 1.49 (1.15, 1.92) | 0.003 |
| Education: secondary vs. no education | 1.53 (0.76, 3.05) | 0.232 | 1.32 (1.01, 1.72) | 0.041 |
| Education: higher vs. no education | 1.14 (0.48, 2.74) | 0.765 | 1.24 (0.89, 1.74) | 0.205 |
| Wealth: poorer vs. poorest | 2.58 (0.68, 9.74) | 0.162 | 1.33 (0.94, 1.88) | 0.105 |
| Wealth: middle vs. poorest | 2.82 (0.74, 10.81) | 0.130 | 1.69 (1.23, 2.32) | 0.001 |
| Wealth: richer vs. poorest | 6.45 (1.73, 24.13) | 0.006 | 2.85 (2.06, 3.94) | <0.001 |
| Wealth: richest vs. poorest | 9.37 (2.51, 34.92) | <0.001 | 4.52 (3.22, 6.34) | <0.001 |
| Parity: 1 to 2 children vs. 0 | 1.46 (0.41, 5.16) | 0.558 | 1.34 (0.88, 2.03) | 0.173 |
| Parity: 3 or more children vs. 0 | 1.39 (0.38, 5.04) | 0.618 | 1.47 (0.93, 2.32) | 0.099 |
| Media exposure: any vs. none | 1.12 (0.68, 1.83) | 0.651 | 1.16 (0.96, 1.39) | 0.120 |
| Breastfeeding: yes vs. no | 0.22 (0.06, 0.78) | 0.020 | 0.37 (0.27, 0.53) | <0.001 |
| Working status: employed vs. not | 0.81 (0.50, 1.29) | 0.375 | 0.73 (0.61, 0.88) | <0.001 |
| Marital status: formerly married vs. current | 0.82 (0.37, 1.82) | 0.631 | 0.94 (0.68, 1.30) | 0.721 |

*OR = odds ratio; CI = confidence interval. Primary model: triple burden (yes) vs. all others. Sensitivity model: multiple burden (double or triple) vs. no/single burden. Both models are survey-weighted pooled logistic regressions adjusted for all variables listed plus administrative division. Reference categories: 2017–18; 18–24 years; urban; no education; poorest wealth; 0 children; no media exposure; not breastfeeding; not employed; currently married.*

Age showed the strongest association. Compared to women aged 18 to 24 years, those aged 25 to 34 had 8.8 times higher odds of triple burden (OR = 8.79, 95% CI: 1.81 to 42.66, p = 0.007), while those aged 35 to 49 had 42.0 times higher odds (OR = 42.02, 95% CI: 8.64 to 204.28, p < 0.001). The wide confidence intervals for the oldest age group reflect the sparsity of triple burden events in younger groups. Wealth showed a strong positive gradient, with the richest quintile having 9.4 times higher odds than the poorest (OR = 9.37, 95% CI: 2.51 to 34.92, p < 0.001). Rural residence was not significantly associated with triple burden (OR = 1.01, p = 0.953). Current breastfeeding was significantly associated with lower odds of both triple burden (OR = 0.22, 95% CI: 0.06 to 0.78, p = 0.020) and multiple burden (OR = 0.37, 95% CI: 0.27 to 0.53, p < 0.001).

### 3.4 Adjusted predicted probabilities

Table 5 and Figs 3 and 4 present adjusted predicted probabilities by subgroup. For triple burden, the probability was 0.06% (95% CI: 0.00, 0.16) among women aged 18 to 24 years, rising to 0.56% (95% CI: 0.27, 0.85) among those aged 25 to 34 years, and 2.59% (95% CI: 1.89, 3.29) among those aged 35 to 49 years. The wealth gradient was steep: from 0.30% (95% CI: 0.00, 0.67) in the poorest quintile to 2.70% (95% CI: 1.79, 3.61) in the richest, a ninefold gradient. Urban and rural women had similar predicted triple burden probabilities (1.41% vs. 1.43%).

**Fig 3.**
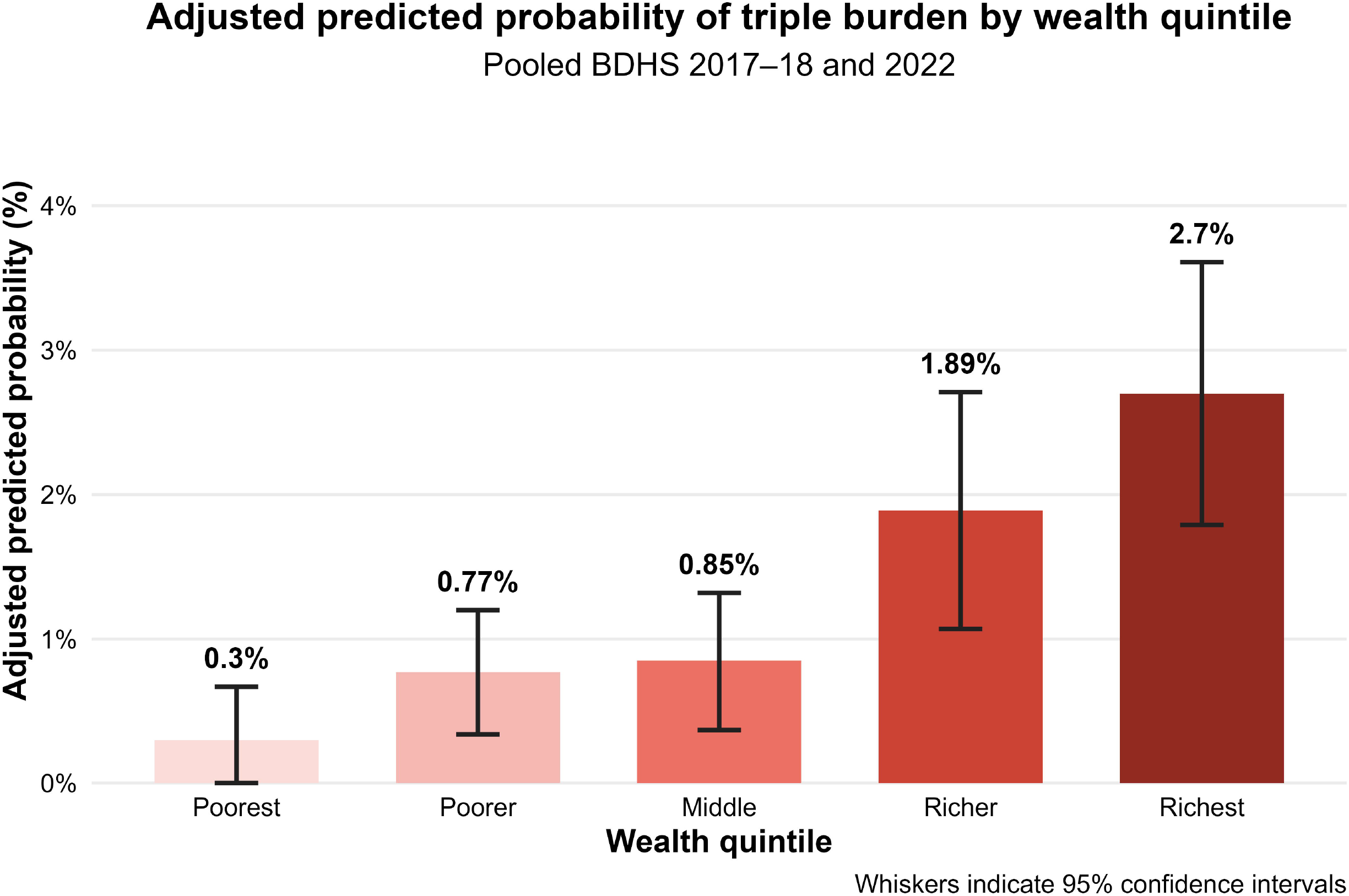
Adjusted predicted probability of triple cardiometabolic burden by wealth quintile, estimated from the pooled BDHS 2017–18 and 2022 survey-weighted logistic regression model.

**Fig 4.**
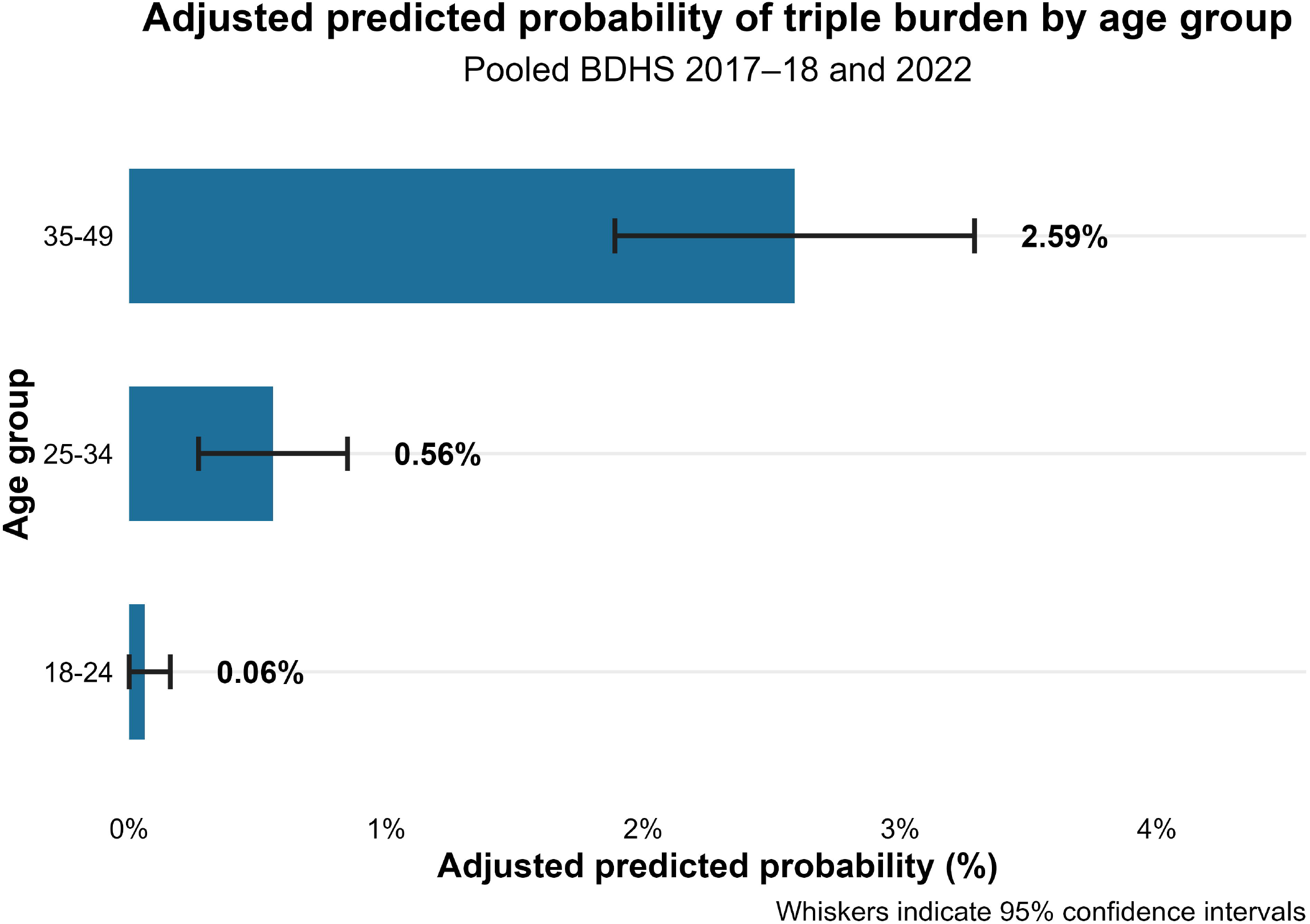
Adjusted predicted probability of triple cardiometabolic burden by age group, estimated from the pooled BDHS 2017–18 and 2022 survey-weighted logistic regression model.

**Table 5.** Adjusted predicted probabilities (%) of triple burden and multiple burden by sociodemographic subgroup, pooled BDHS 2017–18 and 2022.

| **Variable** | **Category** | **Triple burden% (95% CI)** | **Multiple burden% (95% CI)** |
|---|---|---|---|
| Survey year | 2017–18 | 1.20 (0.82, 1.59) | 9.73 (8.73, 10.74) |
| Survey year | 2022 | 1.61 (1.20, 2.02) | 9.88 (8.95, 10.80) |
| Age group | 18–24 years | 0.06 (0.00, 0.16) | 2.22 (1.39, 3.05) |
| Age group | 25–34 years | 0.56 (0.27, 0.85) | 8.01 (6.90, 9.12) |
| Age group | 35–49 years | 2.59 (1.89, 3.29) | 14.19 (12.72, 15.66) |
| Residence | Urban | 1.41 (0.99, 1.83) | 10.61 (9.38, 11.83) |
| Residence | Rural | 1.43 (1.01, 1.85) | 9.38 (8.51, 10.25) |
| Education | No education | 1.14 (0.51, 1.77) | 7.89 (6.41, 9.38) |
| Education | Primary | 1.28 (0.79, 1.78) | 10.97 (9.64, 12.30) |
| Education | Secondary | 1.71 (1.17, 2.25) | 9.96 (8.86, 11.06) |
| Education | Higher | 1.30 (0.60, 2.00) | 9.49 (7.70, 11.27) |
| Wealth quintile | Poorest | 0.30 (0.00, 0.67) | 4.68 (3.50, 5.86) |
| Wealth quintile | Poorer | 0.77 (0.34, 1.20) | 6.09 (4.86, 7.32) |
| Wealth quintile | Middle | 0.85 (0.37, 1.32) | 7.53 (6.23, 8.84) |
| Wealth quintile | Richer | 1.89 (1.07, 2.71) | 11.82 (10.13, 13.51) |
| Wealth quintile | Richest | 2.70 (1.79, 3.61) | 17.08 (14.86, 19.30) |

*Adjusted predicted probabilities estimated using marginal standardisation from pooled survey-weighted logistic models, holding all other covariates at observed values.*

### 3.5 Temporal decomposition

Table 6 presents the temporal decomposition of the change in triple burden. Observed triple-burden prevalence increased from 1.12% in 2017–18 to 1.73% in 2022, an absolute increase of 0.61 percentage points. The total model-predicted change was 0.61 percentage points (95% CI: 0.05 to 1.18). The average composition effect was 0.20 percentage points (95% CI: 0.07 to 0.33), accounting for 32.6% of the model-predicted change, while the average year/residual effect was 0.41 percentage points (95% CI: −0.15 to 0.98), accounting for 67.4%. The confidence intervals for the total model-predicted change and composition effect excluded zero, whereas the interval for the year/residual effect included zero. These model-based associations remain descriptive and should not be interpreted causally. The multiple-burden sensitivity analysis yielded a model-predicted change of 1.01 percentage points (95% CI: −0.32 to 2.34), with a composition effect of 0.86 percentage points (95% CI: 0.55 to 1.18). These decomposition estimates are not directly equivalent to the adjusted survey-year odds ratio, because they quantify changes in predicted probabilities rather than a conditional odds ratio.

**Table 6.** Decomposition of the change in triple burden and multiple burden prevalence, BDHS 2017–18 to BDHS 2022.

| **Component** | **Triple burden (pp)** | **% of change** | **Multiple burden (pp)** |
|---|---|---|---|
| Observed prevalence, BDHS 2017–18 | 1.12 (0.75, 1.48) |  | 9.31 (8.30, 10.31) |
| Observed prevalence, BDHS 2022 | 1.73 (1.29, 2.17) |  | 10.31 (9.30, 11.32) |
| **Total model-predicted change** | **0.61 (0.05, 1.18)** | 100.0 | **1.01 (-0.32, 2.34)** |
| Average composition effect (both reference groups) | 0.20 (0.07, 0.33) | 32.6 | 0.86 (0.55, 1.18) |
| Average year/residual effect | 0.41 (-0.15, 0.98) | 67.4 | 0.14 (-1.25, 1.53) |

*pp = percentage points. Decomposition used pooled nonlinear standardisation with both BDHS 2017–18 and BDHS 2022 as reference groups; reported values are averages of both estimates. Wide confidence intervals indicate uncertainty in the estimated contributions of the decomposition components. Observed prevalence values are percentages (%), whereas changes and decomposition effects are expressed in percentage points (pp).*

### 3.6 Socioeconomic inequality: concentration index

Table 7 and Fig 5 present concentration indices. For triple burden, the Wagstaff index was 0.519 (95% CI: 0.406, 0.632) in 2017–18 and 0.344 (95% CI: 0.219, 0.469) in 2022, both positive and statistically significant, indicating strong pro-rich concentration in both periods. The magnitude appeared to decline between waves, but no formal test of statistical difference was conducted; the change should be described as apparent rather than confirmed. For multiple burden, the Wagstaff index was 0.370 (95% CI: 0.314, 0.426) in 2017–18 and 0.289 (95% CI: 0.236, 0.343) in 2022, also consistently pro-rich (S2 and S3 Figs).

**Fig 5.**
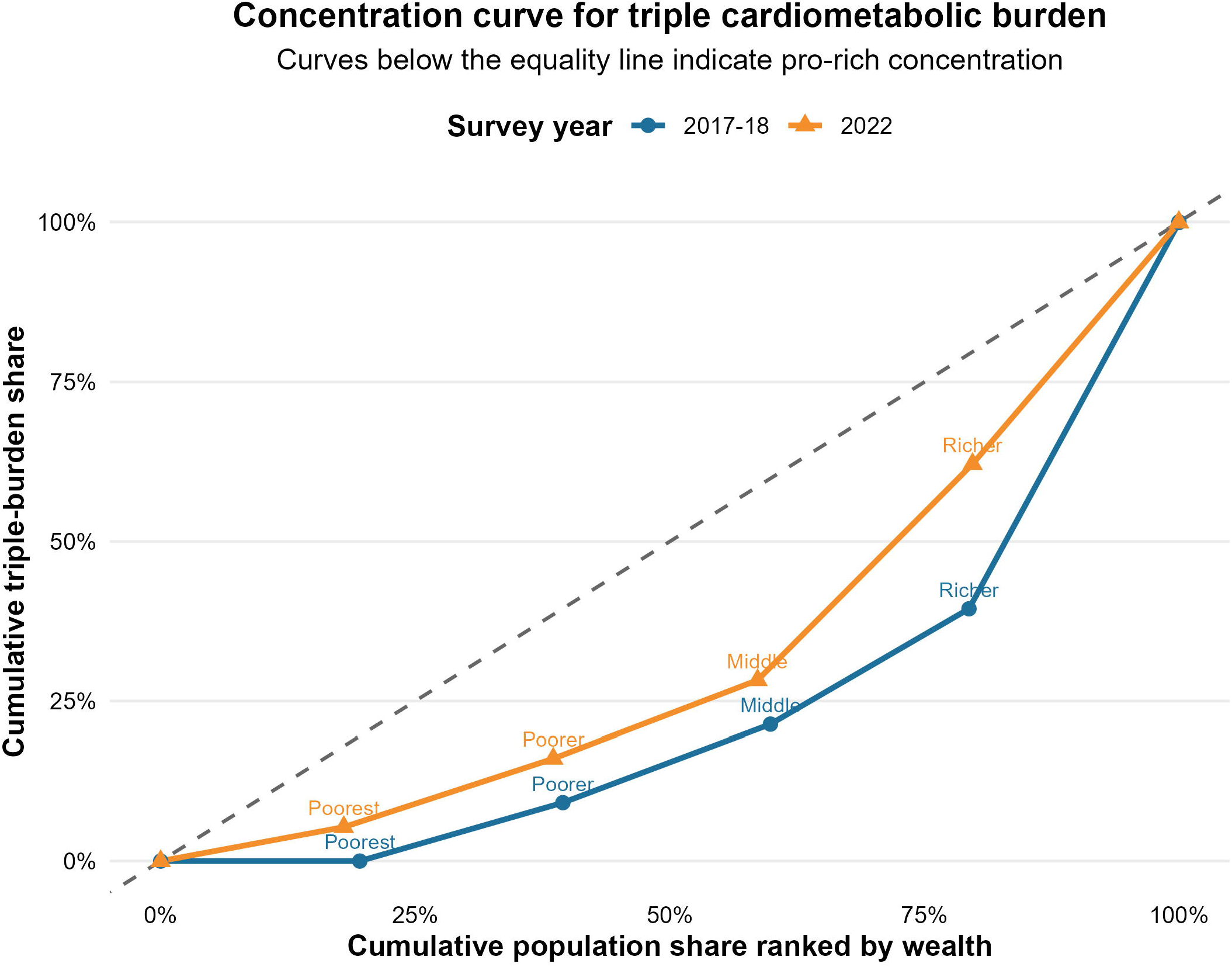
Concentration curve for triple cardiometabolic burden by wealth quintile, BDHS 2017–18 and BDHS 2022.

**Table 7.** Concentration indices (with 95% confidence intervals) for triple burden and multiple burden, BDHS 2017–18 and BDHS 2022.

| **Wave** | **Outcome** | **Standard CI (95% CI)** | **Wagstaff CI (95% CI)** | **Erreygers CI (95% CI)** | **Direction** |
|---|---|---|---|---|---|
| 2017–18 | Triple burden | 0.513 (0.402, 0.625) | 0.519 (0.406, 0.632) | 0.023 (0.014, 0.032) | Pro-rich |
| 2022 | Triple burden | 0.338 (0.216, 0.460) | 0.344 (0.219, 0.469) | 0.023 (0.013, 0.034) | Pro-rich |
| 2017–18 | Multiple burden | 0.336 (0.285, 0.387) | 0.370 (0.314, 0.426) | 0.125 (0.102, 0.148) | Pro-rich |
| 2022 | Multiple burden | 0.260 (0.211, 0.308) | 0.289 (0.236, 0.343) | 0.107 (0.085, 0.129) | Pro-rich |

*CI = confidence interval. Standard CI, Wagstaff CI, and Erreygers CI denote the standard, Wagstaff-normalised, and Erreygers-corrected concentration indices, respectively. Positive values indicate burden concentrated among wealthier women. Wagstaff normalisation adjusts for the bounded binary nature of the outcome [29]. No formal statistical test of the difference between waves was conducted; the decline in magnitude should be described as apparent rather than confirmed.*

### 3.7 Sensitivity analyses

Table 8 and S1 Fig present triple burden prevalence under all six threshold combinations (the main definition and five alternatives). Across all scenarios, triple burden was consistently higher in 2022 than in 2017–18. Under the broadest definition (BMI of 25 or above and SBP/DBP of 130/80 or above), triple burden was 3.50% in 2017–18 and 5.06% in 2022. Under the most restrictive definition (BMI of 30 or above and SBP/DBP of 140/90 or above), it was 0.72% and 0.98% respectively. With BMI ≥30, the original 18–24-year age reference group had no triple-burden events, making the original age-group odds ratios unreliable. Additional survey-weighted models comparing women aged 35–49 with those aged 18–34 yielded ORs of 8.70 (95% CI: 3.07 to 24.68) for hypertension (HTN) ≥140/90 and 3.92 (95% CI: 1.88 to 8.15) for HTN ≥130/80. These sparse-event sensitivity results warrant caution. Adjusted odds ratios for age, wealth, and breastfeeding under each scenario are given in S2 Table, with the changed age contrast identified in the footnote.

**Table 8.** Triple burden and multiple burden prevalence (%) under alternative BMI and hypertension threshold scenarios.

| **Scenario** | **2017–18 triple burden % (95% CI)** | **2022 triple burden % (95% CI)** | **2017–18 multiple burden % (95% CI)** | **2022 multiple burden % (95% CI)** |
|---|---|---|---|---|
| **Main: BMI ≥27.5 and HTN ≥140/90 (JNC-7)** | **1.12 (0.75, 1.48)** | **1.73 (1.29, 2.17)** | **9.31 (8.30, 10.31)** | **10.31 (9.30, 11.32)** |
| BMI ≥25 and HTN ≥140/90 | 2.13 (1.62, 2.63) | 2.90 (2.30, 3.50) | 15.02 (13.74, 16.31) | 15.05 (13.82, 16.28) |
| BMI ≥30 and HTN ≥140/90 | 0.72 (0.42, 1.02) | 0.98 (0.66, 1.31) | 5.77 (4.96, 6.58) | 7.30 (6.44, 8.16) |
| BMI ≥27.5 and HTN ≥130/80 (AHA/ACC 2017) | 1.79 (1.32, 2.27) | 2.95 (2.40, 3.49) | 15.82 (14.56, 17.08) | 16.92 (15.62, 18.22) |
| BMI ≥25 and HTN ≥130/80 | 3.50 (2.84, 4.16) | 5.06 (4.30, 5.83) | 25.69 (24.17, 27.21) | 25.23 (23.72, 26.75) |
| BMI ≥30 and HTN ≥130/80 | 0.95 (0.59, 1.30) | 1.57 (1.17, 1.97) | 10.10 (9.02, 11.18) | 11.89 (10.79, 12.99) |

*HTN = hypertension threshold. All scenarios applied the same diabetes definition (FPG 7.0 mmol/L or medication). Bold row = primary analysis. BMI ≥30 triple-burden models had no events in the original 18–24-year reference group; additional collapsed-age robustness estimates are presented in S2 Table.*

## 4. Discussion

### 4.1 Key results

This study provides nationally representative evidence on cardiometabolic triple burden among reproductive-aged women in Bangladesh, using a four-category intraindividual burden variable across two BDHS survey waves. Taken together, the findings point to a consistent picture. Triple burden increased from 1.12% to 1.73%, a 54.5% relative increase. Age (OR = 42.02 for women aged 35 to 49 years vs. 18 to 24 years) and wealth (OR = 9.37 for richest vs. poorest) are the dominant determinants. Breastfeeding was significantly associated with lower odds of triple burden. Temporal decomposition attributed 32.6% of model-predicted change to composition and 67.4% to year/residual effects; the composition confidence interval excluded zero, whereas the year/residual confidence interval included zero. Triple burden is strongly concentrated among wealthier women, with the Wagstaff index declining in apparent magnitude from 0.519 to 0.344. The study extends previous Bangladesh-based evidence [15–17,34], which examined these conditions separately, as two-condition comorbidity, or as clustering, but not triple burden as a distinct outcome, and which did not use BDHS 2022.

### 4.2 Triple burden in the context of Bangladesh’s nutritional transition

The higher triple burden in 2022 is consistent with Bangladesh’s position in the nutritional transition. A comprehensive review of nutritional transition in South Asia identified Bangladesh as a country where rising income and urbanization are simultaneously increasing NCD burden while traditional undernutrition persists [6]. Rapid urbanization, with the country’s urban population projected to more than double by 2050 [4,5], is often accompanied by dietary shifts toward processed foods and increased sedentary behaviour [6].

### 4.3 Interpreting the diabetes and hypertension trends

The 66.3% relative increase in measured diabetes prevalence warrants careful interpretation. A relative change of this magnitude over approximately four years is much larger than the gradual increases projected in global epidemiological models [2,3]. At least three explanations could plausibly contribute, and they are not mutually exclusive: a genuine rise in incidence tied to the ongoing nutritional transition, wider glucose-testing coverage in BDHS 2022 that captured previously undiagnosed cases, and differences in fasting protocol or measurement procedure between the two survey waves. This study cannot distinguish among these possibilities, so the diabetes findings should be read with that caveat in mind.

The decline in measured hypertension prevalence from 22.12% to 16.42% is harder to interpret than it first appears. This study’s case definition classifies women taking antihypertensive medication as hypertensive regardless of their measured blood pressure, so the decline cannot be attributed to successfully treated women being reclassified as non-hypertensive — that mechanism would only apply under a purely measurement-based definition, which is not the one used here. Plausible contributors instead include sampling variation, differences in blood pressure measurement procedure between waves, or a genuine change in prevalence; the present data cannot distinguish among them.

### 4.4 Determinants: age and wealth

The approximately 42-fold higher odds of triple burden among women aged 35 to 49 years may reflect cumulative biological exposure to risk factors, declining metabolic reserve, and hormonal changes associated with ageing [35]. This age dependence mirrors findings from studies of cardiometabolic multimorbidity in other settings [20,21], and is particularly salient in the South Asian context where cardiometabolic risk accrues at lower BMI thresholds than in European populations [23,24], meaning conditions may manifest earlier in the reproductive life course.

The ninefold wealth gradient in predicted triple burden probability (0.30% poorest to 2.70% richest) and the 9.4-fold OR for the richest vs. poorest quintile are consistent with the pro-rich pattern of cardiometabolic multimorbidity documented across LMICs [18,19] and may reflect an earlier stage of the nutritional transition, although this study did not test that explanation; residence, notably, was not associated with triple burden in our data (OR = 1.01).

### 4.5 Breastfeeding and education

An important finding is the significant inverse association of breastfeeding with triple burden (OR = 0.22) and multiple burden (OR = 0.37). Evidence from high-income settings suggests lactation improves postpartum glucose metabolism, reduces blood pressure, and promotes weight loss through caloric expenditure [36,37]. Although current breastfeeding was inversely associated with cardiometabolic burden, the cross-sectional design does not establish a protective causal effect. Differences in postpartum status, age, and other unmeasured factors may contribute to this association. Further longitudinal research is needed to clarify its interpretation.

The non-monotonic education gradient for multiple burden, where primary (OR = 1.49) and secondary (OR = 1.32) education are associated with higher burden than no education but higher education is not significant, may partly reflect occupational or lifestyle differences among women with intermediate education, though this study did not measure occupation directly and this explanation remains speculative.

### 4.6 Temporal decomposition of the increase

The decomposition point estimates suggested that compositional differences and year/residual effects accounted for approximately 32.6% and 67.4%, respectively, of the model-predicted change in triple burden. The confidence interval for the composition effect excluded zero, whereas that for the year/residual effect included zero; the latter contribution remains uncertain. For multiple burden, the composition effect accounted for approximately 85.9% of the model-predicted change (0.864 of 1.006 percentage points), although this result should also be interpreted cautiously. The decomposition findings are descriptive and do not establish causal explanations for changes between survey waves. Both survey waves were used as reference groups to reduce sensitivity to reference-group selection [31,32].

### 4.7 Socioeconomic inequality and policy implications

At 0.519 in 2017–18, the Wagstaff concentration index points to an extremely pro-rich distribution of triple burden. The apparent decline to 0.344 in 2022 should be interpreted with caution, because the two indices capture different aspects of inequality. The Wagstaff index is a relative measure and was close to the standard concentration index in both waves (0.519 vs. 0.513 in 2017–18; 0.344 vs. 0.338 in 2022), so its decline reflects a lower relative concentration of triple burden among wealthier women. The Erreygers index, an absolute measure that scales the concentration index by prevalence, remained essentially unchanged (0.023 in both waves), consistent with the rise in prevalence from 1.12% to 1.73% offsetting the lower relative concentration [29,30]. Relative inequality may therefore have declined while absolute inequality did not change, although no formal test of the difference between waves was conducted. This study therefore does not conclude that pro-rich concentration of triple burden meaningfully narrowed between waves, and any interpretation of early diffusion toward middle-wealth groups is treated as tentative rather than established. The concentration curves lying below the line of equality are consistent with the pro-rich pattern in both waves (Fig 5). The lower Wagstaff index for multiple burden (0.370 in 2017–18; 0.289 in 2022), which combines double and triple burden, is consistent with a less concentrated wealth distribution once double burden cases are included alongside triple burden — though, as with the wave-to-wave comparison above, this difference was not formally tested and should be read as descriptive rather than confirmed.

The cardiometabolic health of reproductive-aged women has consequences extending well beyond their own morbidity. Maternal obesity is independently associated with an increased risk of gestational hypertension, preeclampsia, gestational diabetes mellitus, caesarean delivery, and preterm birth [7,8]. A multi-centre retrospective cohort study documented increases in maternal obesity (21.0% to 26.2%) and gestational diabetes mellitus (15.9% to 28.1%) from 2016 to 2022, signaling an accelerating obstetric burden in that cohort [38]. Through the Developmental Origins of Health and Disease framework, in-utero exposure to maternal metabolic dysfunction may programme increased cardiometabolic risk in offspring [9,10], potentially perpetuating the epidemic across generations.

The findings suggest several potential policy implications. Integrated cardiometabolic screening combining BMI measurement, blood pressure assessment, and fasting glucose testing could be considered for integration into family planning and postnatal care services and, using pregnancy-specific diagnostic criteria, antenatal care, subject to feasibility and resource assessment at community clinic and upazilla health complex levels. Bangladesh’s existing Essential Service Package for primary care provides a platform for this integration without requiring parallel infrastructure, though facility-readiness surveys indicate that joint antenatal and NCD service readiness remains low nationally [39]. The dominant age gradient argues for age-stratified screening protocols that prioritise women aged 35 to 49 years. The strong wealth gradient and positive concentration indices indicate that triple-burden prevalence is disproportionately concentrated among wealthier women. However, these findings do not establish which wealth group accounts for the largest absolute number of affected women. Given that the Wagstaff (relative) and Erreygers (absolute) indices point in different directions on whether this concentration is narrowing (as noted above), policy targeting should not yet assume diffusion toward middle-wealth groups. This dual pattern may support both targeted clinical services for higher-wealth groups and population-level structural interventions; because BDHS lacks diet and physical activity data, this study cannot indicate which interventions would be most effective. Breastfeeding support has established maternal and child health benefits, but the observed cross-sectional association does not establish its effectiveness as an intervention to prevent cardiometabolic triple burden. The primary healthcare system of Bangladesh has been documented as poorly equipped for NCD management at scale [40], underscoring the need for integrating cardiometabolic screening into existing maternal health platforms.

### 4.8 Strengths, limitations, and generalizability

This study has several important strengths. It uses two recent, nationally representative BDHS waves with measured biomarkers, enabling assessment of temporal change. It focuses exclusively on reproductive-aged women, providing evidence for a population rarely studied as a distinct group in cardiometabolic multimorbidity research. It constructs an intraindividual four-category burden variable and explicitly addresses the sparsity of triple burden by modelling triple burden as a binary outcome rather than a four-category outcome. Both Wagstaff and Erreygers concentration indices with 95% CIs are reported. Reference-group sensitivity of the decomposition was addressed by using both waves as reference groups and averaging the results.

Limitations include: pregnant women were excluded because pregnancy alters BMI, blood pressure, and glucose, so the findings apply to non-pregnant ever-married women and should not be generalized to antenatal populations, for whom pregnancy-specific diagnostic criteria apply; the cross-sectional design precludes causal inference; BDHS biomarker data are collected from a subsample, reducing precision for rare outcomes; the pooled regression produced very wide confidence intervals for triple burden associations in sparse subgroups; self-reported medication use may be subject to recall bias and may have differed in completeness between waves; BDHS lacks detailed dietary intake, physical activity, or lipid biomarker data; the extraordinary increase in diabetes prevalence may partly reflect measurement or ascertainment differences rather than true incidence change; the DHS wealth index may not be directly comparable between waves if the constituent assets differ; no formal statistical test of the difference between concentration indices across waves was conducted; the decomposition confidence intervals were approximated using the delta method and may not fully capture sampling uncertainty in the covariate distributions; and the decomposition cannot capture unmeasured structural determinants.

### 4.9 Conclusions

Cardiometabolic triple burden was uncommon among ever-married, non-pregnant women aged 18–49 years in Bangladesh, but its estimated prevalence was higher in BDHS 2022 (1.73%) than in BDHS 2017–18 (1.12%). The adjusted survey-year association was not statistically significant. Decomposition indicated contributions from both compositional differences and year/residual factors; the composition effect confidence interval excluded zero, whereas that for the year/residual effect included zero. These associations do not establish causal contributions. Older age and higher household wealth were strongly associated with triple burden, while current breastfeeding showed an inverse association. Triple burden was disproportionately concentrated among wealthier women in both waves, but changes in the magnitude of socioeconomic inequality could not be established conclusively.

These findings have important implications for maternal and intergenerational health in Bangladesh. Integrated cardiometabolic screening for all three conditions embedded within family planning and postnatal care platforms, and within antenatal care using pregnancy-specific criteria, at community clinic and upazilla health complex levels warrants consideration, particularly for women aged 35 to 49 years. Structural interventions targeting the urban food environment, physical activity infrastructure, and breastfeeding support may merit evaluation. Future research priorities include longitudinal cohort studies examining the incidence and progression of triple burden from pre-conception through the postpartum period; studies linking maternal triple burden to specific pregnancy outcomes in Bangladeshi women; and assessment of the impact of integrated NCD and reproductive health service delivery models on cardiometabolic screening coverage in community clinic settings.

## Supporting information

S1 Checklist

## Abbreviations

AHA/ACC: American Heart Association / American College of Cardiology
BDHS: Bangladesh Demographic and Health Survey
BMI: Body Mass Index
BP: Blood Pressure
CI: Concentration Index; Confidence Interval (context-dependent)
DBP: Diastolic Blood Pressure
DHS: Demographic and Health Survey
FPG: Fasting Plasma Glucose
HTN: Hypertension
IR: Individual Recode
JNC-7: Joint National Committee on Prevention, Detection, Evaluation, and Treatment of High Blood Pressure, Seventh Report
LMIC: Low- and Middle-Income Country/Countries
NCD: Non-Communicable Disease
NIPORT: National Institute of Population Research and Training
OR: Odds Ratio
pp: Percentage Point(s)
PR: Person Recode
PSU: Primary Sampling Unit
SBP: Systolic Blood Pressure
STROBE: Strengthening the Reporting of Observational Studies in Epidemiology
USAID: United States Agency for International Development
WHO: World Health Organization

## Author contributions

Conceptualization: JA and RN. Data curation: JA. Formal analysis: JA. Investigation: JA. Methodology: JA. Project administration: JA. Validation: RN. Visualization: RN. Writing: original draft: JA and RN; review and editing: JA and RN. All authors read and approved the final manuscript.

## Data Availability

The BDHS 2017–18 and BDHS 2022 datasets are publicly available from The DHS Program at https://dhsprogram.com following registration and formal data request approval. No additional individual-level datasets were generated for this study. Analysis code is available from the corresponding author upon reasonable request. The analysis code is available from the corresponding author upon reasonable request.

## Acknowledgments

The authors acknowledge the NIPORT, Bangladesh, and The DHS Program for making the BDHS 2017–18 and BDHS 2022 datasets publicly available and providing technical documentation. The authors received no specific funding for this work.

## Supporting information

**S1 Checklist.** STROBE statement checklist for observational studies (cross-sectional design).

**S1 Table.** Weighted prevalence (%) with 95% confidence intervals of cardiometabolic burden categories by background characteristics among ever-married non-pregnant women aged 18–49 years, BDHS 2017–18 and BDHS 2022.

**S2 Table.** Selected adjusted odds ratios (age, wealth, breastfeeding; collapsed-age robustness estimates for the two BMI ≥30 triple-burden scenarios) for triple burden and multiple burden under alternative BMI and hypertension thresholds among ever-married non-pregnant women aged 18–49 years, pooled BDHS 2017–18 and 2022 (n = 9,164).

**S1 Fig.** Triple burden prevalence under alternative BMI and hypertension threshold combinations, BDHS 2017–18 and BDHS 2022. HTN = hypertension threshold (SBP/DBP, mmHg); BMI in kg/m².

**S2 Fig.** Concentration curve for multiple cardiometabolic burden by wealth quintile, BDHS 2017–18 and BDHS 2022.

**S3 Fig.** Concentration index (standard), Wagstaff corrected, and Erreygers corrected concentration indices for triple burden and multiple burden by survey year, BDHS 2017–18 and BDHS 2022. In the triple burden panel the standard and Wagstaff values nearly coincide; exact values are in Table 7.

## References

1. Ali M, Amin MR, Jarl J, Saha S. Prevalence, trends, and inequality in noncommunicable diseases in Bangladesh: evidence from Bangladesh Demographic and Health Surveys 2011 and 2017–18. Public Health Chall. 2024;3: e148. doi: 10.1002/puh2.148

2. Ong KL, Stafford LK, McLaughlin SA, Boyko EJ, Vollset SE, Smith AE, et al. Global, regional, and national burden of diabetes from 1990 to 2021, with projections of prevalence to 2050: a systematic analysis for the Global Burden of Disease Study 2021. Lancet. 2023;402(10397): 203–234. doi: 10.1016/S0140-6736(23)01301-6

3. International Diabetes Federation. IDF Diabetes Atlas. 10th ed. Brussels: International Diabetes Federation; 2021. Available from: https://www.diabetesatlas.org

4. United Nations, Department of Economic and Social Affairs, Population Division. World Urbanization Prospects: The 2018 Revision. New York: United Nations; 2019.

5. United Nations Development Programme. Asia-Pacific Human Development Report 2016. Shaping the future: how changing demographics can power human development. Bangkok: UNDP Asia-Pacific Regional Centre; 2016.

6. Bishwajit G. Nutrition transition in South Asia: the emergence of non-communicable chronic diseases. F1000Res. 2015;4: 8. doi: 10.12688/f1000research.5732.2

7. Lourenço J, Guedes-Martins L. Pathophysiology of maternal obesity and hypertension in pregnancy. J Cardiovasc Dev Dis. 2025;12(3): 91. doi: 10.3390/jcdd12030091

8. Gaillard R. Maternal obesity during pregnancy and cardiovascular development and disease in the offspring. Eur J Epidemiol. 2015;30(11): 1141–1152. doi: 10.1007/s10654-015-0085-7

9. Plagemann A. A matter of insulin: developmental programming of body weight regulation. J Matern Fetal Neonatal Med. 2008;21(3): 143–148. doi: 10.1080/14767050801929869

10. Poston L. Developmental programming and diabetes – the human experience and insight from animal models. Best Pract Res Clin Endocrinol Metab. 2010;24(4): 541–552. doi: 10.1016/j.beem.2010.05.007

11. Rabiee A, Hossain MA, Poojari A. Adipose tissue insulin resistance: a key driver of metabolic syndrome pathogenesis. Biomedicines. 2025;13(10): 2376. doi: 10.3390/biomedicines13102376

12. Gastaldelli A. Role of beta-cell dysfunction, ectopic fat accumulation and insulin resistance in the pathogenesis of type 2 diabetes mellitus. Diabetes Res Clin Pract. 2011;93 Suppl 1: S60–S65. doi: 10.1016/S0168-8227(11)70015-8

13. Li M, Chi X, Wang Y, Setrerrahmane S, Xie W, Xu H. Trends in insulin resistance: insights into mechanisms and therapeutic strategy. Signal Transduct Target Ther. 2022;7(1): 216. doi: 10.1038/s41392-022-01073-0

14. Reaven GM. Banting lecture 1988. Role of insulin resistance in human disease. Diabetes. 1988;37(12): 1595–1607. doi: 10.2337/diabetes.37.12.1595

15. Kibria GMA, Hossen S, Gibson DG. The burden of hypertension, diabetes, and overweight/obesity by sedentary work pattern in Bangladesh: analysis of Demographic and Health Survey 2017–18. PLOS Glob Public Health. 2024;4(2): e0002788. doi: 10.1371/journal.pgph.0002788

16. Nguyen PH, Tauseef S, Khuong LQ, Das Gupta R, Billah SM, Menon P, et al. Underweight, overweight or obesity, diabetes, and hypertension in Bangladesh, 2004 to 2018. PLoS One. 2022;17(9): e0275151. doi: 10.1371/journal.pone.0275151

17. Kibria GMA, Hashan MR, Hossain MM, Zaman SB, Stennett CA. Clustering of hypertension, diabetes and overweight/obesity according to socioeconomic status among Bangladeshi adults. J Biosoc Sci. 2021;53(2): 157–166. doi: 10.1017/S0021932020000085

18. Afshar S, Roderick PJ, Kowal P, Dimitrov BD, Hill AG. Multimorbidity and the inequalities of global ageing: a cross-sectional study of 28 countries using the World Health Surveys. BMC Public Health. 2015;15: 776. doi: 10.1186/s12889-015-2008-7

19. Tan MMC, Barbosa MG, Pinho PJMR, Assefa E, Keinert AÁM, Hanlon C, et al. Determinants of multimorbidity in low- and middle-income countries: a systematic review of longitudinal studies and discovery of evidence gaps. Obes Rev. 2024;25(2): e13661. doi: 10.1111/obr.13661

20. Otieno P, Asiki G, Aheto JMK, Wilunda C, Sanya RE, Wami W, et al. Cardiometabolic multimorbidity associated with moderate and severe disabilities: results from the Study on Global AGEing and Adult Health (SAGE) Wave 2 in Ghana and South Africa. Glob Heart. 2023;18(1): 9. doi: 10.5334/gh.1188

21. Zhao Y, Zhang H, Liu X, Desloge A, Wang Q, Zhao S, et al. The prevalence of cardiometabolic multimorbidity and its associations with health outcomes among women in China. Front Cardiovasc Med. 2023;10: 922932. doi: 10.3389/fcvm.2023.922932

22. National Institute of Population Research and Training (NIPORT), ICF. Bangladesh Demographic and Health Survey 2022: final report. Dhaka, Bangladesh, and Rockville, Maryland, USA: NIPORT and ICF; 2024.

23. WHO Expert Consultation. Appropriate body-mass index for Asian populations and its implications for policy and intervention strategies. Lancet. 2004;363(9403): 157–163. doi: 10.1016/S0140-6736(03)15268-3

24. Caleyachetty R, Barber TM, Mohammed N, et al. Ethnicity-specific BMI cutoffs for obesity based on type 2 diabetes risk in England: a population-based cohort study. Lancet Diabetes Endocrinol. 2021;9(7): 419–426. doi: 10.1016/S2213-8587(21)00088-7

25. World Health Organization. A global brief on hypertension: silent killer, global public health crisis: World Health Day 2013. Geneva: World Health Organization; 2013. Report No.: WHO/DCO/WHD/2013.2.

26. Chobanian AV, Bakris GL, Black HR, Cushman WC, Green LA, Izzo JL Jr, et al. Seventh report of the Joint National Committee on Prevention, Detection, Evaluation, and Treatment of High Blood Pressure. Hypertension. 2003;42(6): 1206–1252. doi: 10.1161/01.HYP.0000107251.49515.c2

27. World Health Organization, International Diabetes Federation. Definition and diagnosis of diabetes mellitus and intermediate hyperglycaemia: report of a WHO/IDF consultation. Geneva: World Health Organization; 2006.

28. Whelton PK, Carey RM, Aronow WS, Casey DE Jr, Collins KJ, Dennison Himmelfarb C, et al. 2017 ACC/AHA/AAPA/ABC/ACPM/AGS/APhA/ASH/ASPC/NMA/PCNA guideline for the prevention, detection, evaluation, and management of high blood pressure in adults: a report of the American College of Cardiology/American Heart Association Task Force on Clinical Practice Guidelines. Hypertension. 2018;71(6): e13-e115. doi: 10.1161/HYP.0000000000000065

29. Wagstaff A. The concentration index of a binary outcome revisited. Health Econ. 2011;20(10): 1155–1160. doi: 10.1002/hec.1752

30. Erreygers G. Correcting the concentration index. J Health Econ. 2009;28(2): 504–515. doi: 10.1016/j.jhealeco.2008.02.003

31. Sinning M, Hahn M, Bauer TK. The Blinder–Oaxaca decomposition for nonlinear regression models. Stata J. 2008;8(4): 480–492. doi: 10.1177/1536867X0800800402

32. Fairlie RW. An extension of the Blinder-Oaxaca decomposition technique to logit and probit models. J Econ Soc Meas. 2005;30(4): 305–316. doi: 10.3233/JEM-2005-0259

33. von Elm E, Altman DG, Egger M, Pocock SJ, Gøtzsche PC, Vandenbroucke JP. The Strengthening the Reporting of Observational Studies in Epidemiology (STROBE) statement: guidelines for reporting observational studies. Lancet. 2007;370(9596): 1453–1457. doi: 10.1016/S0140-6736(07)61602-X

34. Kundu S, Rahman MA, Kabir H, Al Banna MH, Hagan JE Jr, Srem-Sai M, et al. Diabetes, hypertension, and comorbidity among Bangladeshi adults: associated factors and socio-economic inequalities. J Cardiovasc Dev Dis. 2023;10(1): 7. doi: 10.3390/jcdd10010007

35. Marlatt KL, Pitynski-Miller DR, Gavin KM, Moreau KL, Melanson EL, Santoro N, et al. Body composition and cardiometabolic health across the menopause transition. Obesity (Silver Spring). 2022;30(1): 14–27. doi: 10.1002/oby.23289

36. Gunderson EP. Impact of breastfeeding on maternal metabolism: implications for women with gestational diabetes. Curr Diab Rep. 2014;14(2): 460. doi: 10.1007/s11892-013-0460-2

37. Stuebe AM, Schwarz EB, Grewen K, Rich-Edwards JW, Michels KB, Foster EM, et al. Duration of lactation and incidence of maternal hypertension: a longitudinal cohort study. Am J Epidemiol. 2011;174(10): 1147–1158. doi: 10.1093/aje/kwr227

38. Belsti Y, Palmer KR, Moran LJ, Rolnik DL, Goldstein R, Mousa A, Enticott J, Teede HJ. Trends in cardiometabolic conditions and pregnancy outcomes: a retrospective cohort study in south-eastern Melbourne. BMJ Open. 2025;15(10): e101777. doi: 10.1136/bmjopen-2025-101777

39. Thapa DK, Acharya K, Karki A, Cleary M. Health facility readiness to provide antenatal care (ANC) and non-communicable disease (NCD) services in Nepal and Bangladesh: analysis of facility-based surveys. PLoS One. 2023;18(3): e0281357. doi: 10.1371/journal.pone.0281357

40. Kabir A, Karim MN, Billah B. The capacity of primary healthcare facilities in Bangladesh to prevent and control non-communicable diseases. BMC Prim Care. 2023;24(1): 60. doi: 10.1186/s12875-023-02016-6

