## Supplementary material for "Trends, determinants, and socioeconomic inequality in cardiometabolic triple burden among ever-married non-pregnant women aged 18-49 years in Bangladesh: a repeated cross-sectional analysis of BDHS 2017-18 and 2022": S1 Checklist

**S1 Checklist. STROBE statement checklist for observational studies (cross-sectional design).**

| **Section/topic** | **Item no.** | **Recommendation** | **Where reported** |
| --- | --- | --- | --- |
| TITLE AND ABSTRACT | 1 | (a) Indicate the study's design with a commonly used term in the title or abstract | *Title; Abstract* |
|  | 1 | (b) Provide in the abstract an informative and balanced summary of what was done and what was found | *Abstract* |
| **INTRODUCTION** |  |  |  |
| Background/rationale | 2 | Explain the scientific background and rationale for the investigation being reported | *Introduction, Section 1* |
| Objectives | 3 | State specific objectives, including any pre-specified hypotheses | *Introduction, final paragraph* |
| **METHODS** |  |  |  |
| Study design | 4 | Present key elements of study design early in the paper | *Methods, Section 2.1* |
| Setting | 5 | Describe the setting, locations, and relevant dates, including periods of recruitment, exposure, follow-up, and data collection | *Methods, Section 2.1; Table 1* |
| Participants | 6 | (a) Cross-sectional study: Give the eligibility criteria, and the sources and methods of selection of participants | *Methods, Section 2.2; Table 1* |
| Variables | 7 | Clearly define all outcomes, exposures, predictors, potential confounders, and effect modifiers. Give diagnostic criteria, if applicable | Methods, Sections 2.3–2.5 |
| Data sources/ measurement | 8 | For each variable of interest, give sources of data and details of methods of assessment (measurement). Describe comparability of assessment methods if there is more than one group | Methods, Sections 2.1, 2.4 and 2.5 |
| Bias | 9 | Describe any efforts to address potential sources of bias | Methods, Sections 2.2, 2.4 and 2.6; Discussion, Section 4.8 |
| Study size | 10 | Explain how the study size was arrived at | *Methods, Section 2.2; Table 1* |
| Quantitative variables | 11 | Explain how quantitative variables were handled in the analyses. If applicable, describe which groupings were chosen and why | *Methods, Sections 2.3 to 2.5* |
| Statistical methods | 12 | (a) Describe all statistical methods, including those used to control for confounding | *Methods, Section 2.6* |
|  | 12 | (b) Describe any methods used to examine subgroups and interactions | Methods, Section 2.6; Results, Sections 3.2 and 3.4; Table 5; S1 Table (subgroup analyses; interaction analyses not reported) |
|  | 12 | (c) Explain how missing data were addressed | Methods, Section 2.2; Table 1 (biomarker availability and complete-case selection; no additional covariate exclusions in final sample) |
|  | 12 | (d) Cross-sectional study: If applicable, describe analytical methods taking account of sampling strategy | *Methods, Section 2.6 (survey-weighted analyses accounting for primary sampling units and strata)* |
|  | 12 | (e) Describe any sensitivity analyses | *Methods, Section 2.4; Results, Section 3.7; Table 8; S1 Fig; S2 Table* |
| **RESULTS** |  |  |  |
| Participants | 13 | (a) Report numbers of individuals at each stage of study: e.g., numbers potentially eligible, examined for eligibility, confirmed eligible, included in the study, completing follow-up, and analysed | *Table 1* |
|  | 13 | (b) Give reasons for non-participation at each stage | *Methods, Section 2.2; Table 1* |
|  | 13 | (c) Consider use of a flow diagram | *Table 1 (presented as a participant flow table)* |
| Descriptive data | 14 | (a) Give characteristics of study participants (e.g., demographic, clinical, social) and information on exposures and potential confounders | *Results, Section 3.2; S1 Table* |
|  | 14 | (b) Indicate number of participants with missing data for each variable of interest | Methods, Section 2.2; Table 1 (biomarker-related exclusions; no additional covariate missingness in analytical sample) |
| Outcome data | 15 | Cross-sectional study: Report numbers of outcome events or summary measures | *Results, Section 3.2; Tables 2 and 3* |
| Main results | 16 | (a) Give unadjusted estimates and, if applicable, confounder-adjusted estimates and their precision (e.g., 95% CI). Make clear which confounders were adjusted for and why they were included | *Results, Section 3.3; Table 4 (adjusted estimates); S1 Table (unadjusted distributions by characteristic)* |
|  | 16 | (b) Report category boundaries when continuous variables were categorised | *Methods, Sections 2.4 and 2.5* |
|  | 16 | (c) If relevant, consider translating estimates of relative risk into absolute risk for a meaningful time period | *Results, Section 3.4; Table 5 (adjusted predicted probabilities)* |
| Other analyses | 17 | Report other analyses done (e.g. sensitivity or subgroup analyses) | *Results, Sections 3.4 to 3.7; Tables 5 to 8; S1 Table; S2 Table; S1–S3 Figs* |
| **DISCUSSION** |  |  |  |
| Key results | 18 | Summarise key results with reference to study objectives | *Discussion, Section 4.1* |
| Limitations | 19 | Discuss limitations of the study, taking into account sources of potential bias or imprecision. Discuss both direction and magnitude of any potential bias | *Discussion, Section 4.8* |
| Interpretation | 20 | Give a cautious overall interpretation of results considering objectives, limitations, multiplicity of analyses, results from similar studies, and other relevant evidence | *Discussion, Sections 4.1 to 4.7* |
| Generalisability | 21 | Discuss the generalisability (external validity) of the study results | Discussion, Section 4.8 (limitations of study population and biomarker subsample; explicit external-validity statement recommended) |
| **OTHER INFORMATION** |  |  |  |
| Funding | 22 | Give the source of funding and the role of the funders for the present study and, if applicable, for the original study on which the present article is based | *Acknowledgments* |

*STROBE = Strengthening the Reporting of Observational Studies in Epidemiology. Recommendations adapted from: von Elm E, Altman DG, Egger M, Pocock SJ, Gotzsche PC, Vandenbroucke JP; STROBE Initiative. The Strengthening the Reporting of Observational Studies in Epidemiology (STROBE) statement: guidelines for reporting observational studies. Lancet. 2007;370(9596):1453–1457.*

*Reporting note: For STROBE item 21, the manuscript should explicitly state that the analytical population is restricted to ever-married, non-pregnant women aged 18–49 years with complete biomarker measurements. This clarification is not yet fully explicit in Section 4.8.*
