## Supplementary material for "Trends, determinants, and socioeconomic inequality in cardiometabolic triple burden among ever-married non-pregnant women aged 18-49 years in Bangladesh: a repeated cross-sectional analysis of BDHS 2017-18 and 2022": S1 Table

**S1 Table. Weighted prevalence (%) with 95% confidence intervals of cardiometabolic burden categories by background characteristics among ever-married non-pregnant women aged 18–49 years, BDHS 2017–18 and BDHS 2022.**

| **Variable** | **n** | **No burden % (95% CI)** | **Single burden % (95% CI)** | **Double burden % (95% CI)** | **Triple burden % (95% CI)** |
| --- | --- | --- | --- | --- | --- |
| **BDHS 2017–18** | | | | | |
| **Age group (p < 0.001)** | | | | | |
| 18–24 | 1059 | 82.41 (79.74, 85.08) | 15.74 (13.21, 18.28) | 1.85 (1.01, 2.68) | 0.00 (0.00, 0.00) |
| 25–34 | 1663 | 69.33 (66.78, 71.88) | 23.24 (20.88, 25.60) | 6.77 (5.37, 8.17) | 0.66 (0.20, 1.12) |
| 35–49 | 1835 | 48.83 (46.10, 51.57) | 35.61 (33.08, 38.14) | 13.34 (11.46, 15.22) | 2.21 (1.39, 3.03) |
| **Place of residence (p < 0.001)** | | | | | |
| Urban | 1624 | 57.54 (54.66, 60.42) | 28.86 (26.36, 31.37) | 11.68 (9.71, 13.65) | 1.92 (1.07, 2.77) |
| Rural | 2933 | 66.85 (64.90, 68.79) | 25.42 (23.63, 27.20) | 6.91 (5.87, 7.96) | 0.82 (0.43, 1.22) |
| **Education (p = 0.001)** | | | | | |
| No education | 798 | 59.12 (55.37, 62.87) | 32.66 (29.15, 36.18) | 7.54 (5.53, 9.55) | 0.67 (0.07, 1.28) |
| Primary | 1462 | 63.96 (61.17, 66.75) | 26.46 (23.89, 29.04) | 8.77 (7.15, 10.39) | 0.80 (0.29, 1.32) |
| Secondary | 1681 | 66.25 (63.65, 68.85) | 24.62 (22.36, 26.87) | 7.60 (6.22, 8.98) | 1.53 (0.81, 2.25) |
| Higher | 616 | 67.19 (63.11, 71.27) | 22.06 (18.34, 25.79) | 9.45 (6.95, 11.95) | 1.30 (0.48, 2.11) |
| **Household wealth quintile (p < 0.001)** | | | | | |
| Poorest | 901 | 74.96 (71.70, 78.22) | 21.08 (17.93, 24.23) | 3.96 (2.61, 5.31) | 0.00 (0.00, 0.00) |
| Poorer | 879 | 68.94 (65.62, 72.25) | 26.90 (23.73, 30.06) | 3.65 (2.29, 5.02) | 0.51 (0.03, 0.99) |
| Middle | 905 | 66.36 (63.15, 69.57) | 26.12 (23.14, 29.11) | 6.85 (5.07, 8.62) | 0.67 (0.10, 1.23) |
| Richer | 876 | 62.38 (58.72, 66.03) | 27.38 (23.75, 31.02) | 9.21 (7.07, 11.34) | 1.03 (0.20, 1.87) |
| Richest | 996 | 49.75 (46.13, 53.37) | 30.02 (26.91, 33.13) | 16.95 (14.26, 19.65) | 3.28 (1.98, 4.57) |
| **Administrative division (p < 0.001)** | | | | | |
| Barishal | 486 | 62.20 (56.96, 67.44) | 29.62 (24.38, 34.86) | 6.87 (4.38, 9.35) | 1.31 (0.25, 2.37) |
| Chattogram | 634 | 58.20 (54.05, 62.35) | 28.64 (24.89, 32.40) | 11.83 (8.93, 14.73) | 1.33 (0.31, 2.35) |
| Dhaka | 614 | 62.97 (58.73, 67.20) | 26.41 (22.69, 30.13) | 8.75 (6.49, 11.01) | 1.88 (0.70, 3.05) |
| Khulna | 623 | 65.55 (61.37, 69.72) | 24.82 (21.13, 28.52) | 8.76 (6.28, 11.24) | 0.87 (0.18, 1.55) |
| Mymensingh | 487 | 73.17 (68.50, 77.83) | 20.38 (16.24, 24.51) | 5.63 (3.10, 8.16) | 0.82 (0.02, 1.63) |
| Rajshahi | 632 | 66.60 (62.78, 70.42) | 26.86 (23.37, 30.34) | 6.18 (4.28, 8.08) | 0.37 (0.00, 0.78) |
| Rangpur | 591 | 66.71 (62.98, 70.43) | 26.15 (22.39, 29.90) | 6.50 (4.42, 8.58) | 0.64 (0.05, 1.23) |
| Sylhet | 490 | 65.69 (60.75, 70.62) | 26.06 (21.63, 30.49) | 7.20 (4.64, 9.76) | 1.05 (0.15, 1.95) |
| **Parity (p < 0.001)** | | | | | |
| 0 children | 298 | 76.00 (70.84, 81.15) | 18.07 (13.21, 22.94) | 5.22 (2.59, 7.84) | 0.71 (0.00, 1.75) |
| 1–2 children | 2281 | 68.91 (66.76, 71.06) | 23.90 (21.89, 25.91) | 6.37 (5.23, 7.51) | 0.81 (0.39, 1.23) |
| 3 or more children | 1978 | 57.26 (54.67, 59.85) | 30.44 (28.12, 32.77) | 10.76 (9.22, 12.31) | 1.53 (0.89, 2.17) |
| **Media exposure (p < 0.001)** | | | | | |
| No exposure | 1617 | 67.81 (65.20, 70.43) | 25.66 (23.23, 28.09) | 6.07 (4.85, 7.29) | 0.46 (0.07, 0.84) |
| Any exposure | 2940 | 62.51 (60.53, 64.49) | 26.70 (24.86, 28.54) | 9.32 (8.14, 10.50) | 1.47 (0.94, 2.00) |
| **Currently breastfeeding (p < 0.001)** | | | | | |
| No | 3570 | 60.35 (58.46, 62.24) | 28.54 (26.85, 30.22) | 9.73 (8.57, 10.88) | 1.39 (0.93, 1.86) |
| Yes | 987 | 78.86 (76.09, 81.64) | 18.39 (15.74, 21.04) | 2.63 (1.61, 3.65) | 0.12 (0.00, 0.29) |
| **Current working status (p = 0.002)** | | | | | |
| No | 2256 | 61.79 (59.44, 64.14) | 27.15 (25.08, 29.22) | 9.79 (8.28, 11.31) | 1.26 (0.68, 1.84) |
| Yes | 2301 | 66.85 (64.68, 69.03) | 25.55 (23.47, 27.63) | 6.62 (5.51, 7.74) | 0.97 (0.54, 1.41) |
| **Marital status (p = 0.991)** | | | | | |
| Currently married/living with partner | 4264 | 64.37 (62.71, 66.03) | 26.31 (24.79, 27.82) | 8.19 (7.25, 9.14) | 1.13 (0.74, 1.51) |
| Formerly married | 293 | 64.10 (57.85, 70.35) | 26.83 (21.10, 32.56) | 8.13 (4.88, 11.38) | 0.94 (0.00, 2.11) |
| **BDHS 2022** | | | | | |
| **Age group (p < 0.001)** | | | | | |
| 18–24 | 940 | 81.30 (78.47, 84.13) | 16.99 (14.28, 19.71) | 1.59 (0.71, 2.47) | 0.11 (0.00, 0.27) |
| 25–34 | 1597 | 64.93 (62.28, 67.59) | 26.80 (24.25, 29.35) | 7.80 (6.20, 9.40) | 0.47 (0.12, 0.82) |
| 35–49 | 2070 | 51.59 (49.10, 54.08) | 32.50 (30.29, 34.71) | 12.45 (10.85, 14.04) | 3.46 (2.50, 4.41) |
| **Place of residence (p < 0.001)** | | | | | |
| Urban | 1607 | 52.03 (48.63, 55.44) | 33.28 (30.14, 36.42) | 12.29 (10.18, 14.40) | 2.40 (1.47, 3.33) |
| Rural | 3000 | 66.39 (64.54, 68.24) | 24.99 (23.34, 26.65) | 7.15 (6.15, 8.15) | 1.47 (0.98, 1.96) |
| **Education (p = 0.306)** | | | | | |
| No education | 692 | 60.06 (55.96, 64.16) | 30.93 (26.92, 34.95) | 6.98 (4.94, 9.02) | 2.03 (0.78, 3.28) |
| Primary | 1252 | 61.41 (58.46, 64.37) | 26.55 (24.00, 29.10) | 10.22 (8.33, 12.11) | 1.82 (0.95, 2.70) |
| Secondary | 1985 | 63.89 (61.66, 66.12) | 26.53 (24.41, 28.65) | 7.96 (6.58, 9.34) | 1.62 (0.94, 2.29) |
| Higher | 678 | 61.96 (57.74, 66.18) | 27.34 (23.56, 31.12) | 9.13 (6.68, 11.58) | 1.57 (0.43, 2.71) |
| **Household wealth quintile (p < 0.001)** | | | | | |
| Poorest | 831 | 75.05 (71.76, 78.35) | 20.72 (17.57, 23.86) | 3.72 (2.38, 5.06) | 0.51 (0.00, 1.11) |
| Poorer | 908 | 67.52 (64.16, 70.89) | 25.09 (22.12, 28.07) | 6.48 (4.79, 8.18) | 0.90 (0.29, 1.51) |
| Middle | 892 | 65.01 (61.38, 68.65) | 27.21 (23.90, 30.52) | 6.73 (4.96, 8.50) | 1.05 (0.28, 1.83) |
| Richer | 970 | 58.25 (54.57, 61.93) | 28.52 (25.13, 31.90) | 10.45 (8.24, 12.66) | 2.77 (1.36, 4.19) |
| Richest | 1006 | 47.62 (44.26, 50.97) | 34.23 (30.95, 37.51) | 14.92 (12.54, 17.30) | 3.23 (2.02, 4.43) |
| **Administrative division (p = 0.024)** | | | | | |
| Barishal | 527 | 62.05 (57.58, 66.51) | 28.22 (24.55, 31.89) | 8.43 (5.96, 10.90) | 1.30 (0.24, 2.35) |
| Chattogram | 695 | 61.22 (57.31, 65.14) | 26.65 (22.91, 30.38) | 10.02 (7.43, 12.61) | 2.11 (0.79, 3.44) |
| Dhaka | 608 | 58.50 (54.08, 62.91) | 29.67 (25.89, 33.45) | 9.66 (7.17, 12.15) | 2.18 (1.03, 3.32) |
| Khulna | 609 | 62.04 (58.53, 65.55) | 27.04 (23.59, 30.48) | 9.07 (6.94, 11.21) | 1.85 (0.80, 2.91) |
| Mymensingh | 512 | 71.77 (67.64, 75.89) | 21.24 (17.21, 25.27) | 6.07 (3.69, 8.45) | 0.93 (0.13, 1.72) |
| Rajshahi | 601 | 60.90 (56.26, 65.54) | 30.89 (26.89, 34.89) | 6.83 (4.76, 8.90) | 1.38 (0.44, 2.32) |
| Rangpur | 534 | 67.64 (63.22, 72.05) | 24.43 (20.42, 28.44) | 6.96 (4.79, 9.13) | 0.98 (0.16, 1.79) |
| Sylhet | 521 | 63.09 (58.65, 67.53) | 25.28 (20.54, 30.02) | 9.38 (6.49, 12.27) | 2.25 (1.00, 3.49) |
| **Parity (p < 0.001)** | | | | | |
| 0 children | 328 | 70.70 (65.29, 76.11) | 25.18 (19.93, 30.42) | 3.88 (1.68, 6.09) | 0.24 (0.00, 0.70) |
| 1–2 children | 2499 | 63.46 (61.25, 65.68) | 27.10 (25.05, 29.15) | 7.85 (6.65, 9.05) | 1.59 (1.05, 2.12) |
| 3 or more children | 1780 | 59.48 (56.92, 62.04) | 27.95 (25.61, 30.30) | 10.39 (8.77, 12.01) | 2.18 (1.32, 3.03) |
| **Media exposure (p < 0.001)** | | | | | |
| No exposure | 1964 | 68.39 (66.27, 70.52) | 23.48 (21.52, 25.44) | 6.64 (5.38, 7.89) | 1.49 (0.85, 2.13) |
| Any exposure | 2643 | 57.79 (55.49, 60.08) | 30.23 (28.22, 32.25) | 10.07 (8.74, 11.40) | 1.91 (1.29, 2.53) |
| **Currently breastfeeding (p < 0.001)** | | | | | |
| No | 3647 | 57.93 (56.06, 59.80) | 29.65 (27.96, 31.34) | 10.26 (9.13, 11.39) | 2.16 (1.61, 2.71) |
| Yes | 960 | 79.10 (76.16, 82.04) | 18.51 (15.60, 21.41) | 2.28 (1.27, 3.30) | 0.11 (0.00, 0.32) |
| **Current working status (p = 0.138)** | | | | | |
| No | 3098 | 61.22 (59.24, 63.20) | 27.68 (25.88, 29.49) | 9.16 (7.97, 10.36) | 1.93 (1.36, 2.50) |
| Yes | 1509 | 64.58 (61.75, 67.41) | 26.59 (24.00, 29.18) | 7.48 (5.98, 8.99) | 1.35 (0.66, 2.03) |
| **Marital status (p = 0.218)** | | | | | |
| Currently married/living with partner | 4377 | 62.75 (61.08, 64.42) | 27.04 (25.53, 28.55) | 8.50 (7.54, 9.46) | 1.71 (1.26, 2.16) |
| Formerly married | 230 | 55.24 (47.80, 62.68) | 32.47 (25.47, 39.46) | 10.23 (5.94, 14.52) | 2.07 (0.24, 3.89) |

*Values are weighted prevalence % (95% CI) unless otherwise stated. n = unweighted subgroup sample size. P-values are from survey-adjusted chi-square tests of association between each background characteristic and cardiometabolic burden category, within each survey wave. Triple burden = simultaneous co-occurrence of obesity (BMI ≥27.5 kg/m²), hypertension (SBP ≥140 mmHg or DBP ≥90 mmHg, or antihypertensive medication), and diabetes (FPG ≥7.0 mmol/L or glucose-lowering medication). Division names use the current spelling (Barishal, Chattogram) in both waves. BDHS = Bangladesh Demographic and Health Survey; CI = confidence interval; BMI = body mass index; SBP = systolic blood pressure; DBP = diastolic blood pressure; FPG = fasting plasma glucose.*
