## Supplementary material for "Trends, determinants, and socioeconomic inequality in cardiometabolic triple burden among ever-married non-pregnant women aged 18-49 years in Bangladesh: a repeated cross-sectional analysis of BDHS 2017-18 and 2022": S2 Table

**S2 Table. Selected adjusted odds ratios (age, wealth, breastfeeding) for triple burden and multiple burden under alternative BMI and hypertension thresholds among ever-married non-pregnant women aged 18–49 years, pooled BDHS 2017–18 and 2022 (n = 9,164). The two BMI ≥30 triple-burden rows report supplementary collapsed-age robustness models.**

| **Scenario** | **Model** | **Age OR (95% CI)** | **Wealth: richest vs. poorest OR (95% CI)** | **Breastfeeding: yes vs. no OR (95% CI)** |
| --- | --- | --- | --- | --- |
| **Main: BMI ≥27.5 and HTN ≥140/90 (JNC-7)** | **Triple burden** | **8.79 (1.81, 42.66)** | **9.37 (2.51, 34.92)** | **0.22 (0.06, 0.78)** |
| BMI ≥25 and HTN ≥140/90 | Triple burden | 14.35 (4.01, 51.34) | 6.39 (2.84, 14.40) | 0.10 (0.03, 0.34) |
| BMI ≥30 and HTN ≥140/90 (collapsed age: 35–49 vs. 18–34) | Triple burden | 8.70 (3.07, 24.68) | 7.48 (1.45, 38.66) | 0.24 (0.04, 1.28) |
| BMI ≥27.5 and HTN ≥130/80 (AHA/ACC) | Triple burden | 3.09 (1.32, 7.22) | 8.54 (3.58, 20.35) | 0.32 (0.14, 0.73) |
| BMI ≥25 and HTN ≥130/80 | Triple burden | 3.61 (1.84, 7.08) | 6.26 (3.49, 11.23) | 0.25 (0.13, 0.47) |
| BMI ≥30 and HTN ≥130/80 (collapsed age: 35–49 vs. 18–34) | Triple burden | 3.92 (1.88, 8.15) | 17.64 (3.57, 87.22) | 0.41 (0.13, 1.22) |
| **Main: BMI ≥27.5 and HTN ≥140/90 (JNC-7)** | **Multiple burden** | **3.98 (2.64, 6.00)** | **4.52 (3.22, 6.34)** | **0.37 (0.27, 0.53)** |
| BMI ≥25 and HTN ≥140/90 | Multiple burden | 3.43 (2.52, 4.66) | 3.65 (2.73, 4.89) | 0.44 (0.34, 0.57) |
| BMI ≥30 and HTN ≥140/90 | Multiple burden | 7.97 (4.26, 14.90) | 4.59 (3.01, 7.01) | 0.42 (0.27, 0.65) |
| BMI ≥27.5 and HTN ≥130/80 (AHA/ACC) | Multiple burden | 2.89 (2.20, 3.80) | 3.52 (2.72, 4.56) | 0.44 (0.35, 0.56) |
| BMI ≥25 and HTN ≥130/80 | Multiple burden | 2.78 (2.27, 3.40) | 3.26 (2.59, 4.10) | 0.50 (0.42, 0.60) |
| BMI ≥30 and HTN ≥130/80 | Multiple burden | 3.42 (2.35, 4.97) | 4.32 (3.18, 5.88) | 0.44 (0.33, 0.60) |

*OR = odds ratio; CI = confidence interval; BMI = body mass index; HTN = hypertension threshold (SBP/DBP, mmHg), where HTN ≥140/90 corresponds to JNC-7 and HTN ≥130/80 to AHA/ACC 2017; BDHS = Bangladesh Demographic and Health Survey. Models are pooled survey-weighted logistic regressions adjusted for survey year, age, residence, education, wealth quintile, administrative division, parity, media exposure, breastfeeding, working status, and marital status. Bold rows = primary analysis. For most rows, the age OR compares 25–34 with 18–24 years. In the two BMI ≥30 triple-burden scenarios, the original 18–24 group contained zero events; the reported age OR instead compares 35–49 with 18–34 years using additional collapsed-age robustness models (HTN ≥140/90: OR 8.70, 95% CI 3.07–24.68; HTN ≥130/80: OR 3.92, 95% CI 1.88–8.15). The corresponding wealth and breastfeeding ORs in those two rows are from the same collapsed-age models; all other rows use the original three-category age specification. Both additional models converged, but rare events and wide confidence intervals require cautious interpretation. The pooled analysis included 9,164 women; 5,259 were aged 18–34 and 3,905 aged 35–49.*
