## Supplementary figures and images for "Trends, determinants, and socioeconomic inequality in cardiometabolic triple burden among ever-married non-pregnant women aged 18-49 years in Bangladesh: a repeated cross-sectional analysis of BDHS 2017-18 and 2022"

### S1,S2,S3 Fig

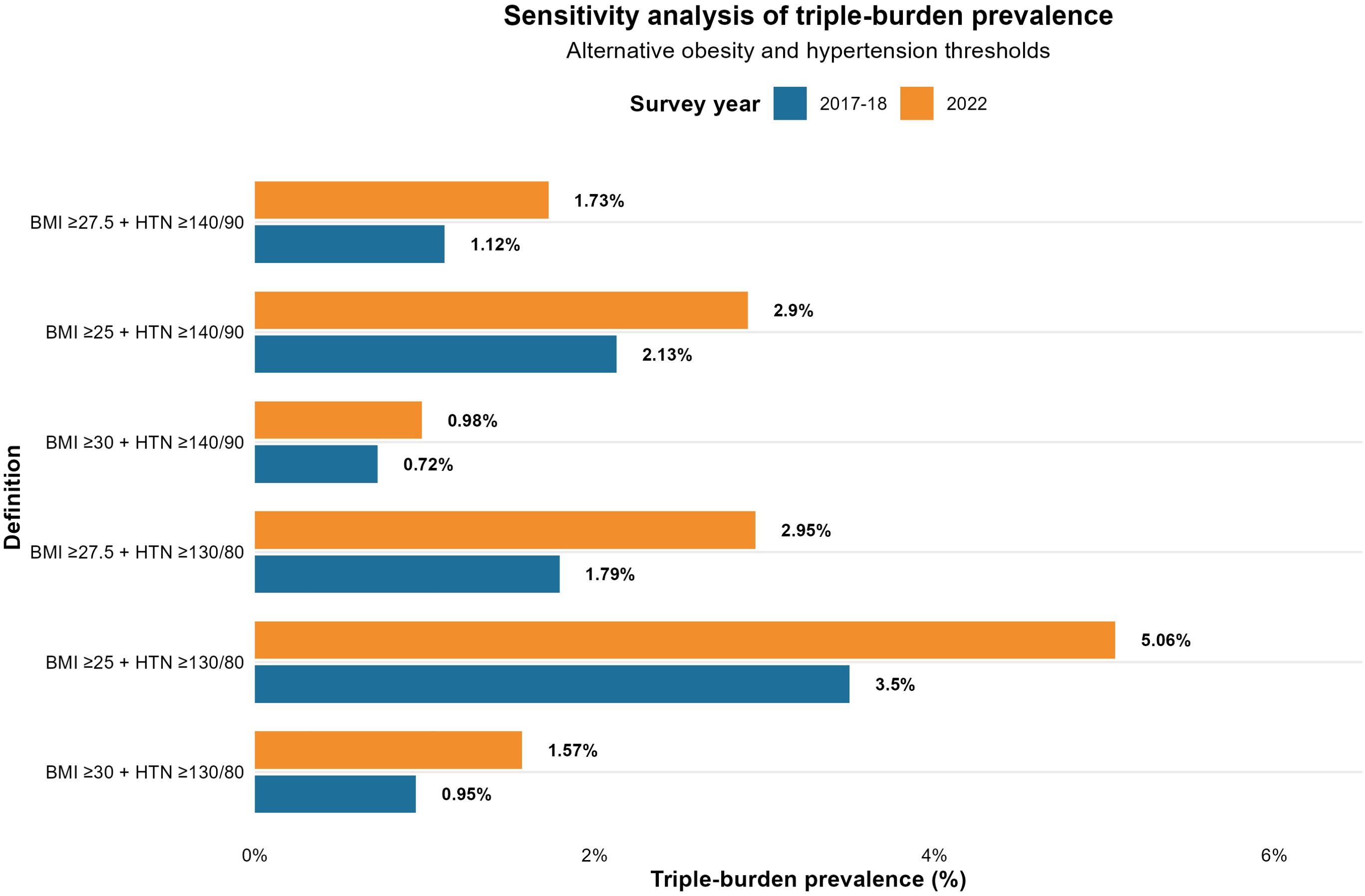

Sensitivity analysis of triple-burden prevalence
Alternative obesity and hypertension thresholds
Survey year
2017-18
2022
Definition
BMI ≥27.5 + HTN ≥140/90
1.73%
1.12%
BMI ≥25 + HTN ≥140/90
2.9%
2.13%
BMI ≥30 + HTN ≥140/90
0.98%
0.72%
BMI ≥27.5 + HTN ≥130/80
2.95%
1.79%
BMI ≥25 + HTN ≥130/80
5.06%
3.5%
BMI ≥30 + HTN ≥130/80
1.57%
0.95%
0%
2%
4%
6%
Triple-burden prevalence (%)

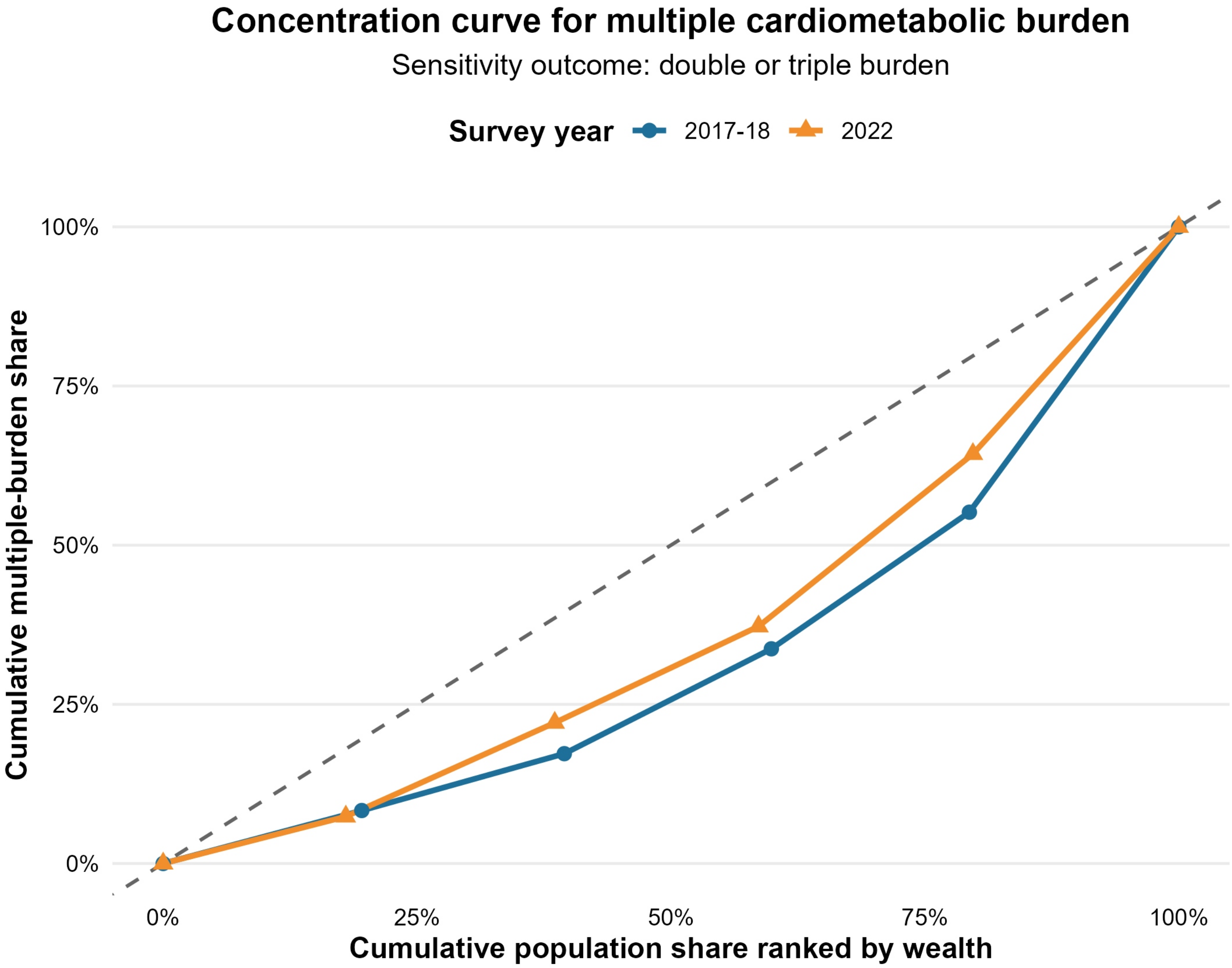

Concentration curve for multiple cardiometabolic burden
Sensitivity outcome: double or triple burden
Survey year
2017-18
2022
Cumulative multiple-burden share
100%
75%
50%
25%
0%
0%
25%
50%
75%
100%
Cumulative population share ranked by wealth

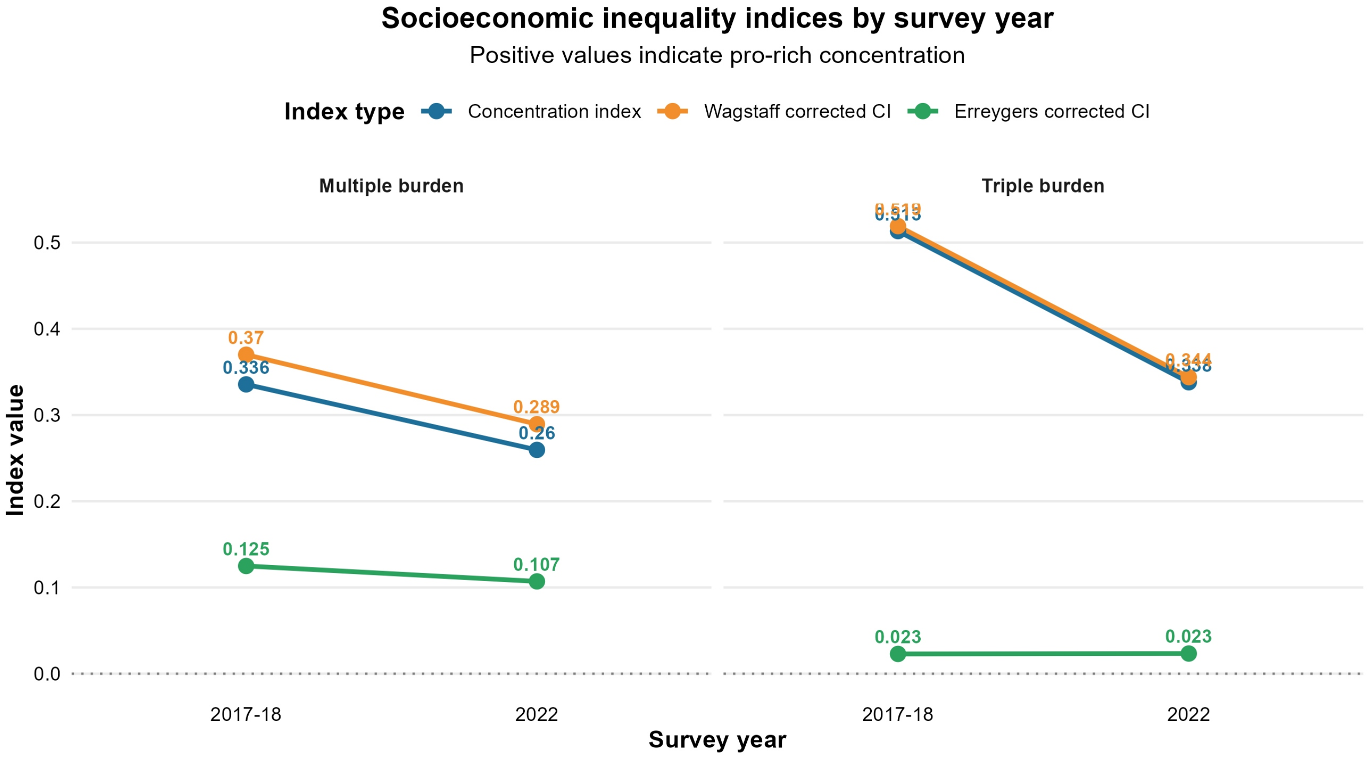


Socioeconomic inequality indices by survey year
Positive values indicate pro-rich concentration
Index type
Concentration index
Wagstaff corrected CI
Erreygers corrected CI
Multiple burden
Triple burden
Index value
0.5
0.4
0.3
0.2
0.1
0.0
0.37
0.336
0.289
0.26
0.125
0.107
0.519
0.513
0.344
0.338
0.023
0.023
2017-18
2022
2017-18
2022
Survey year
